# *MUC1* repeat variation links ancient adaptation to trade-offs in modern disease

**DOI:** 10.64898/2026.12.03.26369593

**Authors:** Petar Pajic, Bida Gu, Carsyn Bonesteel, Ryan J. Chen, Mark J.P. Chaisson, Omer Gokcumen, Stacy A. Malaker

## Abstract

Mucin-1 (MUC1) helps form the protective mucus barrier across human tissues. A variable number tandem repeat (VNTR) generates hypervariation in length of the encoded glycosylated domain. Why this heterogeneity persists in an otherwise conserved gene remains unclear. Here we combine pangenomic analysis of 822 human long-read haplotypes with ancient and archaic genomes to reconstruct *MUC1* evolution. VNTR alleles clustered into short, medium, long, and extreme length-groups. *MUC1*-long evolved in humans at least 45,000 years ago and rose in frequency under positive selection in Holocene Europe. Selection intensified alongside the rise of zoonotic pathogens following animal husbandry, suggesting that its expanded glycosylated domain may have strengthened barrier function. This protection carries physiological costs across tissues, with long alleles associated with detrimental kidney and pregnancy traits. Conversely, *MUC1*-short shows signatures of convergent adaptation in Tibetan and Andean highlanders, and is associated with higher hemoglobin levels but greater gastric cancer risk. These findings suggest that pleiotropic trade-offs sustain *MUC1* repeat copy number variation, while changing environments alter the selective value of different lengths. Hypervariable VNTRs can thus fuel rapid evolution, linking ancient adaptations to present-day disease.

## Main

Recent human evolution has been shaped by profound ecological transitions, including diet^1,2^, denser settlements^3^, animal domestication^4^, pathogen exposure^5^, and high-altitude habitation^6^. Studies of human adaptation have primarily focused on single nucleotide variants^7^ and, increasingly, structural variation^8^. Variable number tandem repeats (VNTRs) are repeated sequences that can rapidly expand and contract, continually generating genetic variation on which natural selection can act^9^. VNTRs have contributed to the evolution of mucin glycoproteins, where changes in repeat copy number directly alter glycosylation density^10^. As such, mucin VNTRs are becoming increasingly recognized as contributors to both missing heritability of disease^11^ and population-specific adaptation^12,13^.

Mucin-1 (MUC1) is a critical component of the glycocalyx, a membrane-tethered mucus barrier on the surface of mammalian epithelial cells. Through biophysical and biochemical properties of its glycosylated domain, MUC1 limits pathogen access, regulates immune signaling, and when dysregulated, promotes immune evasion in tumors^14,15^. This domain is encoded by an exonic VNTR whose repeat copy number directly alters protein length and glycosylation^10^ (**Fig. 1a**). In humans, this VNTR is hyperpolymorphic^16^, and alleles containing more repeats are associated with adverse renal traits^11^. Variation in VNTR length could therefore influence both epithelial defense and physiological traits. How such extensive variation arose within an otherwise conserved gene and why it persists in a functional domain of an important protein remain unclear.

**Fig. 1:**
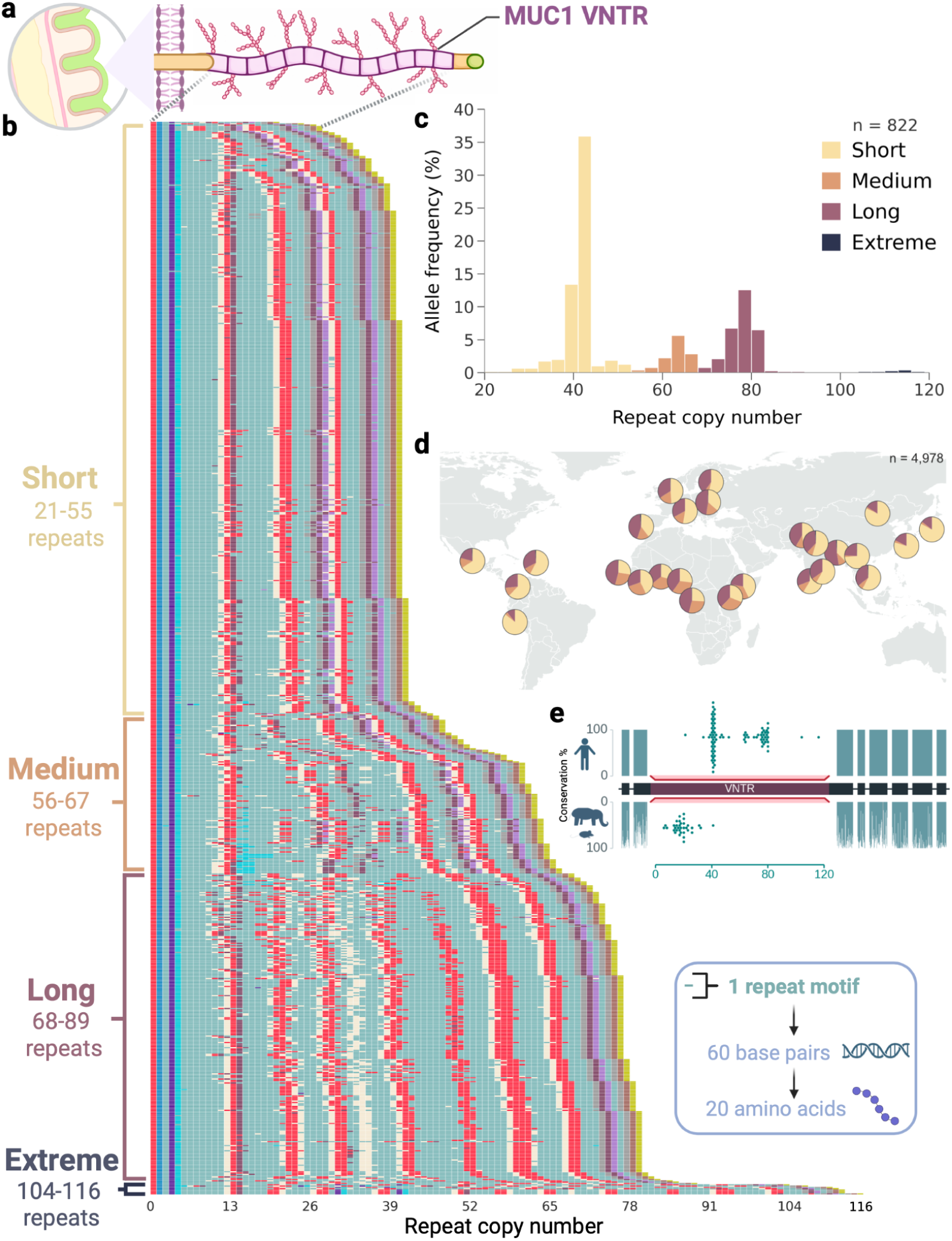
Global variation in *MUC1* VNTR length and motif architecture. **a,** The extracellular VNTR domain helps form the mucus barrier on epithelium and is densely modified with O-linked glycans. **b,** Motif-resolved representation of 822 *MUC1* haplotypes from PacBio HiFi assemblies. Rows represent haplotypes, tiles represent repeat units and colors distinguish repeat motifs. Haplotypes are ordered by repeat copy number. Brackets indicate length groups: short (<56 repeats), medium (56-67), long (68-89) and extreme (>100). The inset illustrates one 60-nucleotide repeat encoding 20 amino acids. **c,** Distribution of repeat copy number among the 822 haplotypes, shown as allele frequency and colored by length group. **d,** Global population frequencies of the four length groups among 4,978 haplotypes from 2,489 1000 Genomes Project individuals. **e,** Percentages show mean pairwise nucleotide identity among 83 human haplotypes and identity to the human reference across 44 nonhuman mammals. Turquoise dots show repeat copy number alleles. All data found in **Supplementary Table 1**.

Here, we used 822 haplotype-resolved long-read human genome assemblies to characterize *MUC1* VNTR variation and built a pangenome reference for genotyping thousands of modern and ancient short-read genomes. We reconstructed the mutational origins of this variation and integrated its evolutionary history with biobank trait associations. Together, these analyses revealed how major ecological transitions shaped *MUC1* VNTR length evolution and suggest that physiological trade-offs help maintain repeat variation, linking past human adaptations to present-day disease susceptibility.

## Results

### *MUC1* VNTR alleles cluster into distinct length-groups that vary among populations

We resolved *MUC1* VNTR copy number and motif composition at single-repeat resolution across 822 haplotype-resolved long-read human genome assemblies (**Methods**). Using VAMOS we identified 66 *MUC1* repeat copy number alleles spanning 21 to 116 repeats, and 11 distinct repeat motifs (**Fig. 1b,c; Supplementary Fig. 1**). Rather than forming a normal distribution, copy numbers unexpectedly clustered into four distinct length-groups: *MUC1*-short (21-55 repeats), *MUC1*-medium (56-67), *MUC1*-long (68-89) and *MUC1*-extreme (>100) (**Fig. 1b,c**). Each 60 nucleotide repeat motif encodes 20 amino acids, yielding repeat domains ranging from 420 to 2,320 amino acids, a 5.5-fold difference (**Supplementary Fig. 2**). Strikingly, all observed coding variation in *MUC1* was confined to the VNTR-containing exon 2. The remaining exons, including those encoding the cytoplasmic signaling domain, showed no nucleotide variation across humans and were highly conserved (84.2% identity across positions) across 44 analyzed mammals (**Fig. 1e**) and 100 vertebrates (phyloP; **Supplementary Fig. 2**).

*MUC1* length-group frequencies differed substantially across populations (**Supplementary Fig. 3**). To increase sample size and geographic resolution, we constructed a pangenome reference from these haplotypes and used LociTyper to genotype *MUC1* repeat copy number in short-read genomes from 2,489 individuals representing 26 populations in the 1000 Genomes Project (1kGP) (**Methods**). Benchmarking against long-read genotypes showed high accuracy for length-group assignment (**Supplementary Fig. 4**). Among 4,978 haplotypes, *MUC1*-short predominated in East Asian (76%) and admixed American (67%) populations, while *MUC1*-long reached frequencies of 41% in European and 38% in African populations (**Fig. 1d**). *MUC1*-extreme was rare globally (<1%).

We next evaluated linkage disequilibrium (LD) between surrounding single nucleotide polymorphisms (SNPs) and VNTR length backgrounds (**Methods**). The strongest marker was rs760077, with the ancestral T tagging short alleles and A tagging long alleles (*r*^2^ = 0.89; *r*^2^ = 0.93 excluding South Asians; **Supplementary Fig. 5**). Exonic rs4072037-C also tagged long/extreme haplotypes (*r*^2^ = 0.84), and its frequencies among 806,593 individuals reproduced these geographic patterns (gnomAD database; **Supplementary Fig. 6**). These markers allowed us to infer long or short *MUC1* alleles in ancient-genome and biobank datasets where the repeats could not be genotyped directly.

### Human *MUC1* expansion followed two evolutionary routes

To trace the origins of human *MUC1* VNTR variation, we analyzed the orthologous VNTR in 32 long-read genome assemblies representing 19 non-human primate species. Non-human primates carried 5-33 repeats, fewer than the human medium, long, or extreme alleles (**Fig. 2a**). A study comparing humans with 23 chimpanzees likewise found higher and more variable *MUC1* VNTR copy numbers in humans^17^. In addition, several repeat motifs were detected only in humans, whereas humans and other primates shared more similar, likely ancestral, repeat sequences near both ends of the VNTR (**Supplementary Fig. 7**). This indicated that *MUC1* VNTRs expanded within the hominin lineage after divergence from chimpanzees.

**Fig. 2:**
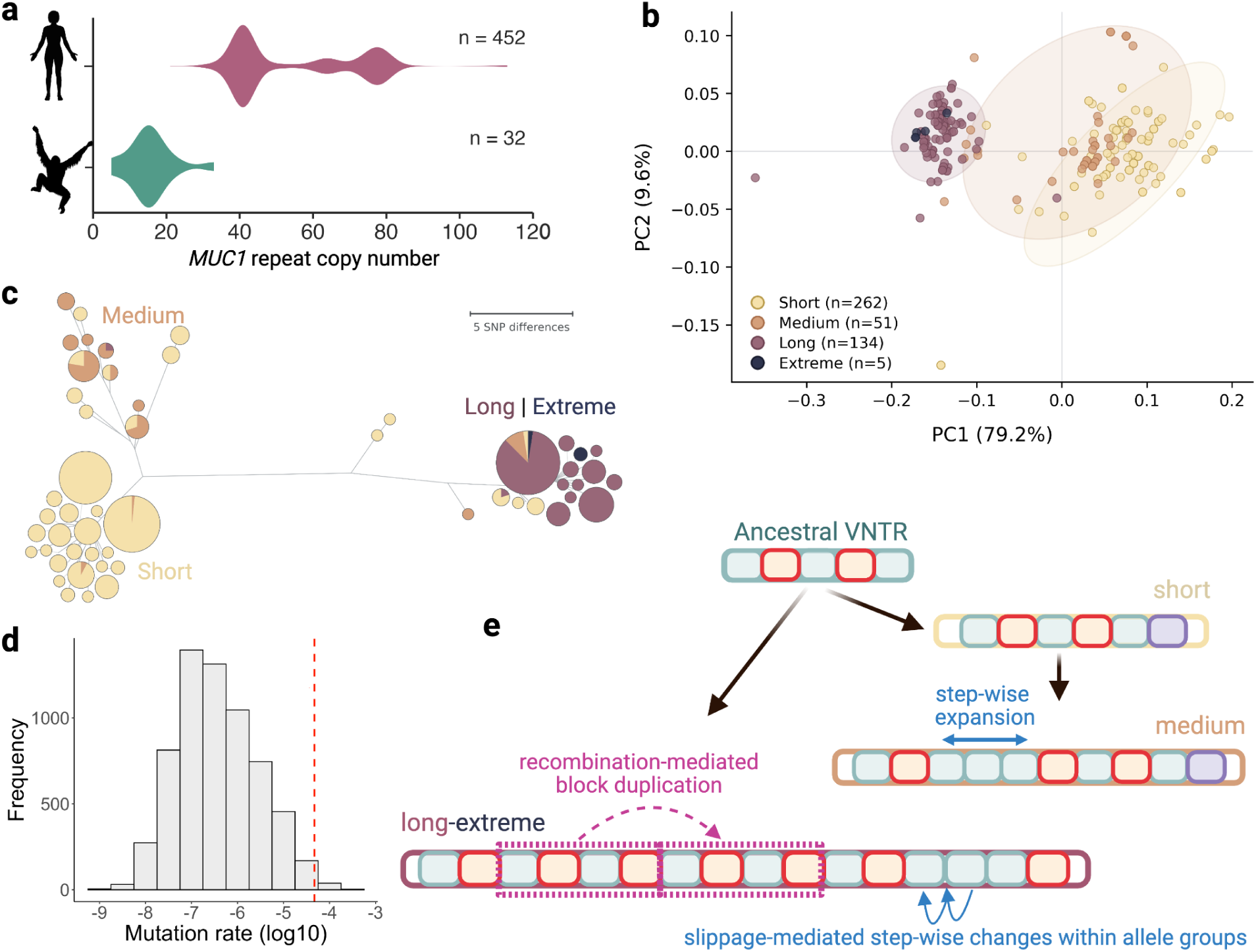
Distinct mutational mechanisms shaped human-specific *MUC1* VNTR expansion. **a,** Repeat copy number distributions for 452 Human Pangenome Reference Consortium (HPRC) haplotypes and 32 non-human primate assemblies representing 19 species. Human alleles span 21-116 repeats, whereas non-human primate alleles span 5-33 repeats; distribution width indicates relative frequency. **b,** Principal-component analysis of Hellinger-transformed relative frequencies of eight variable repeat motifs across 452 HPRC haplotypes (short, *n* = 262; medium, *n* = 51; long, *n* = 134; extreme, *n* = 5). Points represent haplotypes, colors indicate length groups and diamonds mark group centroids. Ellipses show fitted 90% bivariate-normal data regions for the short, medium and long groups. **c,** Unrooted neighbor-joining tree of 53 haplotype groups representing 452 HPRC haplotypes, based on 252 fully called biallelic SNPs within the LD block surrounding *MUC1*. Terminal-node area indicates haplotype count, and colored sectors show length-group composition. Branch lengths are proportional to SNP differences; the scale bar represents five SNP differences. **d,** Genome-wide distribution of estimated mutation rates for exonic VNTRs from Gu *et al.* 2026. The red dashed line marks *MUC1* at 4.6 × 10^-5^ motif changes per motif per generation, above the 99^th^ percentile. **e,** Proposed model of human *MUC1* expansion. Stepwise repeat gains expand short-like alleles into medium alleles, whereas a larger recombination-mediated block duplication produces long alleles, with further expansion generating extreme alleles. Recurrent gains and losses generate copy number variation within each group. Colored blocks represent repeat motifs and are not drawn to scale. Data found in **Supplementary Table 1**.

To compare sequence composition across the four length-groups, we decomposed each haplotype’s VNTR into constituent repeat motifs, identifying 11 distinct motif sequences (labeled M0-M12; **Methods**) (**Supplementary Fig. 1**). Motif differences were concentrated in the central part of the VNTR, where long alleles were enriched for M1/M3 and short alleles for M4/M5 (**Supplementary Fig. 7**). Principal component analysis of relative motif frequencies separated the alleles into two major clusters, grouping short with medium alleles and long with extreme alleles (**Fig. 2b**). A haplotype network and phylogeny of the region surrounding *MUC1* recovered the same division, linking VNTR length and motif composition to distinct haplotype backgrounds (**Fig. 2c, Supplementary Fig. 8**). Chimpanzee alleles more closely resembled human short than long alleles, suggesting a short-like ancestral state for the human *MUC1* VNTR (**Supplementary Figs. 7 and 8**).

VNTR alleles did not cluster perfectly by length-group, where some short alleles clustered with long alleles, and vice versa (**Fig. 2b,c**), indicating that repeat expansions and contractions rapidly shift alleles between length-groups. We therefore compared *MUC1* with other exonic VNTRs using mutation rates inferred by relating repeat-motif gains and losses to molecular-clock estimates of haplotype divergence times (**Methods**). *MUC1* had an estimated mutation rate of 4.6 × 10^-5^ motif changes per motif per generation, placing it above the 99^th^ percentile of all exonic VNTRs in the human genome (**Fig. 2d**). This high mutation rate may help explain the extensive repeat copy number variation within each length-group.

Repeat expansion coupled with high mutation rates can alter amino acid composition or introduce stop codons^18^. Despite rapid repeat turnover, we found no frameshifts within the VNTRs across assemblies (**Methods**). Translating the repeat motifs into peptide sequences revealed that the motifs enriched in long alleles (M1/M3) encoded Asp6Glu/Thr7Ser substitutions, whereas those enriched in short alleles (M4/M5) harbored Pro17Gln/Pro17Ala. Although MUC1 has near-complete O-glycan occupancy across the repeat region, these substitutions may influence the structural preferences and activity of glycosyltransferases^19^. Regardless, independent of which motif is repeated, the predicted glycosylation sites remain conserved across human and non-human primates (**Supplementary Fig. 9**).

We propose a two-route model of human *MUC1* VNTR expansion (**Fig. 2e**). The clustering of short and medium alleles by both motif composition and the genomic regions that flank *MUC1* suggests that *MUC1*-medium arose from *MUC1*-short through incremental repeat gains by replication slippage^20^. By contrast, *MUC1*-long likely arose through a single recombination event that duplicated an entire block of repeats, increasing repeat copy number two- to threefold (**Fig. 1c**), with further expansion producing *MUC1*-extreme (**Fig. 2e**). Despite this rapid turnover, reading frames and predicted glycosylation sites remained conserved, suggesting that purifying selection preserves key features of the glycosylated domain as its length evolves^21^. By extending the glycosylated domain and adding potential O-glycosylation sites, repeat expansion could alter mucus barrier function, including how readily microbes reach the epithelial surface.

### Selection on *MUC1*-long amid rising zoonosis in Europe

To date the emergence of *MUC1*-long in the hominin lineage, we used LociTyper to resolve VNTR lengths in high-coverage archaic and ancient human genomes (**Methods**). All four archaic individuals, spanning 120,000-50,000 BP, carried only short or medium alleles (**Fig. 3a**). In contrast, Ust’-Ishim (∼45,000 BP) carried one medium and one long allele, whereas Peștera Muierii (∼34,000 BP) had a short and medium allele. Screening additional lower-coverage genomes with the rs760077 tag SNP detected the long-associated allele in 1/8 ancient humans (∼45,000 BP-12,000 BP), but in none of the 7 additional archaics (**Supplementary Fig. 10**). *MUC1*-long appears to be a modern human innovation dating back at least 45,000 years.

**Fig. 3:**
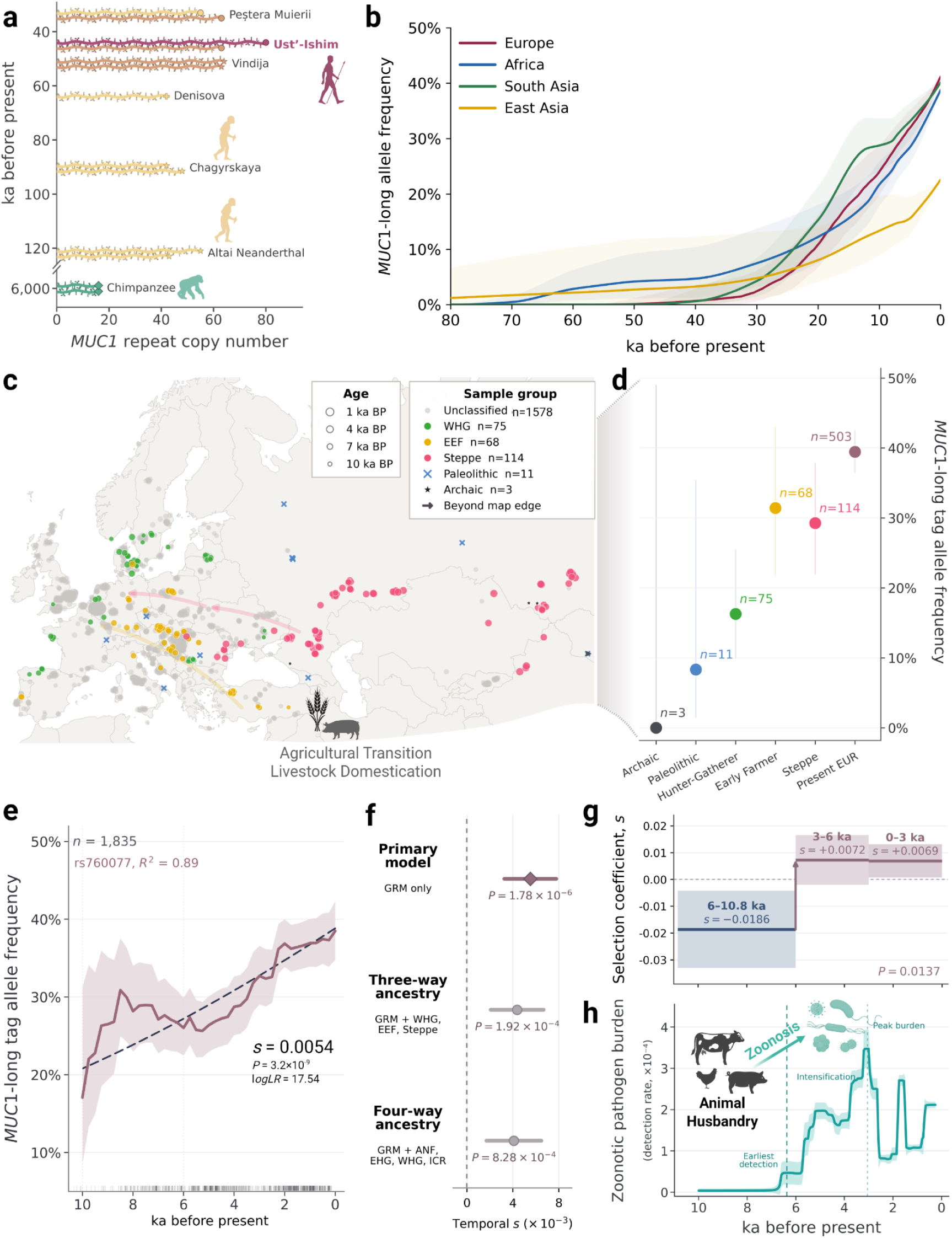
*MUC1*-long rose under selection amid ecological change in Europe. **a,** *MUC1* VNTR copy numbers inferred using LociTyper in archaic human and early modern human genomes. Mucin symbols denote haplotype copy numbers, shapes lineages, and colors length-groups. Chimpanzee haplotypes (green) shown for reference. **b,** CLUES2 frequency trajectories of rs760077-A, which tags long/extreme VNTR alleles globally (*r*^2^ = 0.89), across four geographic regions. Lines show posterior means and shading shows 95% credible intervals. **c,** Locations of 1,835 primary ancient individuals across Europe, Anatolia and the western Eurasian Steppe. Point size denotes age and color denotes sample group; arrows indicate locations beyond the map boundary. **d,** rs760077-A frequencies by temporal and ancestry group, with 95% confidence intervals and sample sizes. **e,** Empirical rs760077-A trajectory with a 95% confidence interval (solid line and shading) and the constant-selection CLUES2 fit (dashed line). Rug marks indicate sample age distribution. **f,** Selection coefficients from binomial mixed models incorporating a genetic relatedness matrix, with or without qpAdm ancestry covariates (*n* = 1,886). Points and bars denote estimates and 95% Wald confidence intervals; *P* values are from two-sided Wald tests. **g,** Period-specific selection coefficients under the model adjusting for relatedness and three-way ancestry. Shading denotes 95% confidence intervals. The two-sided Wald test compares the 6-10.8 and 3-6ka periods. **h,** Eurasian zoonotic-pathogen detection rates replotted from Sikora *et al.* (2025), shown as a proxy for pathogen burden. The line and shading show the posterior trajectory and 95% credible interval. ANF, Anatolian Neolithic farmer; BP, years before present; EEF, early European farmer; EHG, eastern hunter-gatherer; EUR, European; GRM, genetic relatedness matrix; ICR, Iranian/Caucasus-related ancestry; ka, thousand years ago; WHG, western hunter-gatherer. Data found in **Supplementary Table 2**.

To understand how *MUC1*-long reached its present-day high frequencies, we applied CLUES2 to population genealogies inferred with Relate (**Methods**). We reconstructed the frequency history of the *MUC1*-long haplotype, using rs760077-A as a proxy, over the past 80,000 years across Africa, Europe, South Asia and East Asia (**Fig. 3b; Supplementary Fig. 11**). These trajectories suggest that the *MUC1*-long haplotype predates the major out-of-Africa dispersal and subsequently rose in frequency at different times across the four regions, with a pronounced recent increase to 40% in Europe.

Europe’s dense ancient genome record allowed us to examine this inferred rise directly. We analyzed 1,835 individual genomes sampled across Europe, Anatolia and the western Eurasian Steppe dating to approximately 11,300-140 BP (Allen Ancient DNA Resource; **Fig. 3c**). *MUC1*-long was uncommon in Paleolithic anatomically modern humans (∼8%) and western hunter-gatherers (∼16%) but more frequent among early European farmers (∼32%) and Steppe pastoralists (∼30%) (**Fig. 3d; Supplementary Fig. 12**). This rise occurred during profound ecological change and population migrations, raising the question of whether directional selection could have shaped *MUC1*-long frequencies.

CLUES2 supported positive selection favoring *MUC1*-long in Europe during the last 10,000 years (*s* = 0.0054; likelihood-ratio *P* = 3.2 × 10^-9^; **Fig. 3e**). Additional SNPs within the *MUC1*-long haplotype showed concordant frequency changes and were robust to increased sample sizes (AGES cohort^22^, **Supplementary Figs. 13 and 14**). Migrations associated with early farmers and Steppe pastoralists substantially reshaped European ancestry and could shift allele frequencies in ways that mimic selection^23^. Positive selection remained the most parsimonious explanation after adjustment for genetic relatedness and western hunter-gatherer, early European farmer and Steppe ancestry (*s* = 0.00438; *P* = 1.92 × 10^-4^), with similar results under a four-way ancestry model (**Fig. 3f; Methods**).

To test whether selection strength changed during the Holocene, we compared models with a change in selection at nine candidate dates, spaced 1,000 years apart (**Methods**). A transition at approximately 6ka (thousand years ago) yielded the best-supported two-epoch model, improving the fit relative to constant selection (ΔAIC = -5.11). The ancestry-adjusted model supported this shift, with the estimated selection coefficient changing from negative during 6-10.8ka (*s* = -0.0186) to positive during 3-6ka (*s* = 0.0072; Δ*s* = 0.0259; two-sided Wald *P* = 0.01), remaining positive during the last 3,000 years (*s* = 0.0069; **Fig. 3g**).

Agriculture, denser settlements and livestock domestication transformed Europe during the Holocene, creating new opportunities for zoonotic spillover and pathogen transmission^24^. Given MUC1’s role in mucus barrier defense, we hypothesized that *MUC1*-long was favored because its expanded glycosylated domain provided greater protection under rising pathogen pressure. We therefore compared selection history with an ancient DNA record of zoonotic pathogens in Eurasia^25^. Zoonotic pathogens were first detected around 6ka, and continually increased over subsequent millennia (**Fig. 3h**). Strikingly, this rise overlapped with the shift toward positive selection around 6ka, supporting the hypothesis that rising zoonotic pressure drove the spread of *MUC1*-long in Europe.

### *MUC1*-short convergently evolved in highlanders

Among the 26 1kGP populations, Peruvians from Lima (PEL) had the highest frequency of *MUC1*-short (**Fig. 1d**). Given their substantial Indigenous Andean ancestry and a previously found association of *MUC1*-short with higher hematological measures^11^, *i.e.* traits relevant to oxygen delivery under hypoxia, we asked whether this allele was enriched similarly in highlanders. We thus compared Tibetan and Andean (Colla, Quechua, and Aymara) highlanders with Han Chinese (CHB) and Maya lowlanders, respectively.

The short-associated rs760077-T had a frequency of 94% in both Tibetans (*n* = 991) and Andeans (*n* = 426), higher than any 1kGP population (HiLand resource; **Fig. 4a**). Direct VNTR genotyping supported these high frequencies, with *MUC1*-short accounting for 94.4% of 124 Aymara-Andean haplotypes and 97% of 66 Tibetan haplotypes (**Fig. 4a**). However, Maya lowlanders had similarly high frequencies of short-tagging SNPs (**Supplementary Fig. 6**). Long-associated alleles occurred only on chromosomes with European or African local ancestry (**Supplementary Fig. 15**), suggesting that *MUC1*-short was common in the founding population of the Americas.

**Fig. 4:**
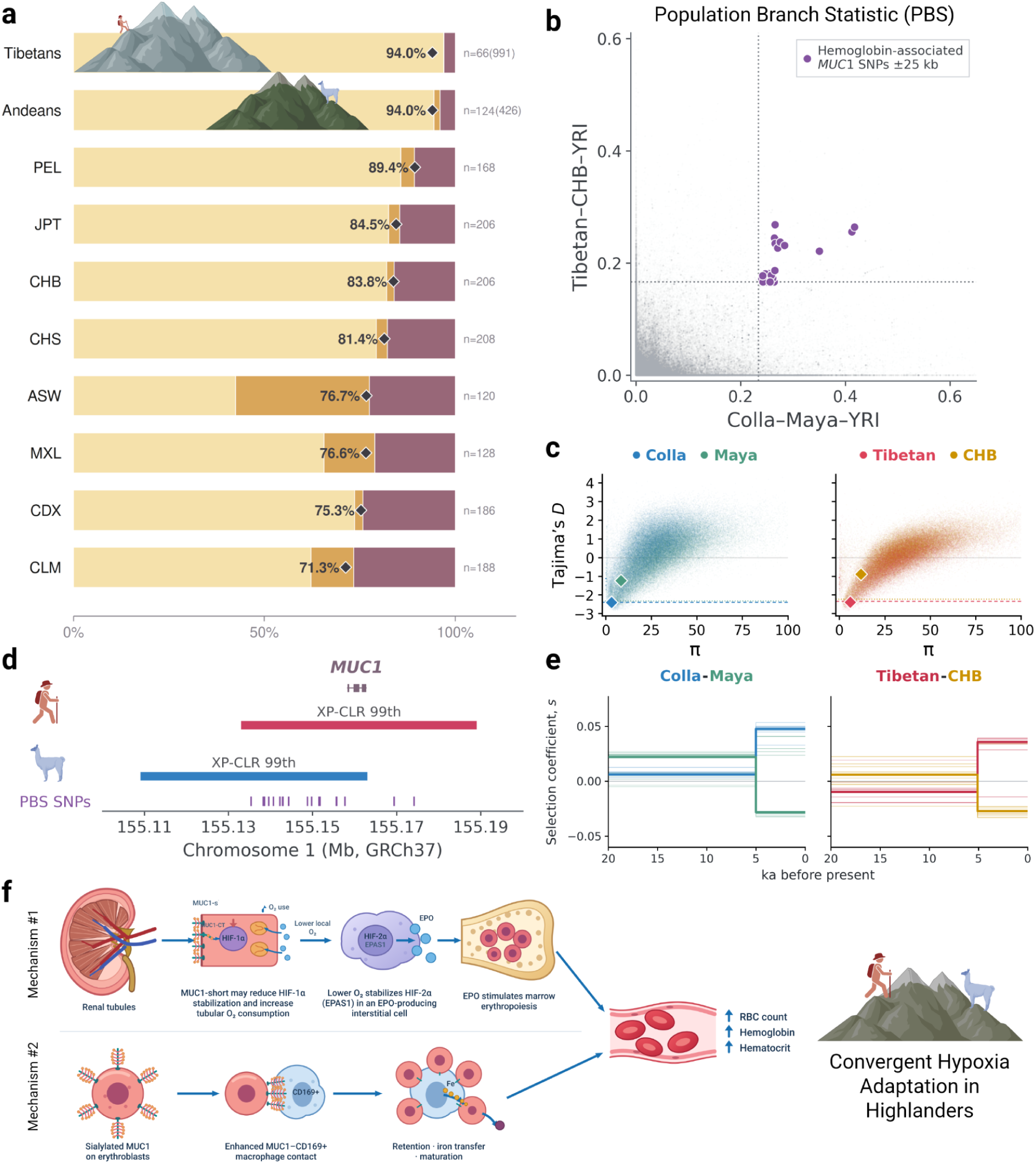
Convergent selection on *MUC1*-short in high-altitude populations. **a,** *MUC1* VNTR length-group frequencies (bars) and rs760077-T frequencies (diamonds). The Andean bars show frequencies in Aymara-Andean haplotypes, and the diamond shows rs760077-T frequency in Quechua. **b,** PBS for Colla-Maya and Tibetan-CHB, with YRI as the outgroup. Dotted lines mark the genome-wide 99^th^ percentiles and purple points (overlapping offset) highlight hemoglobin-associated SNPs near *MUC1*. **c,** Tajima’s *D* versus pairwise SNP diversity (π) across 50-kb windows in Colla Andeans (blue) compared to Maya (green) and Tibetans (red) compared to CHB (yellow). Diamonds mark the *MUC1* window and dashed lines mark the first percentile. **d,** XP-CLR outlier intervals and shared PBS SNPs (purple) near *MUC1*. **e,** CLUES2 selection coefficients for *MUC1*-short-associated alleles before and after 5ka in Colla-Maya and Tibetan-CHB. Bold lines show epoch medians and thin lines show individual SNP estimates. **f,** Proposed mechanisms linking *MUC1*-short to increased erythropoiesis. Data found in **Supplementary Table 3**.

Given the high frequency of *MUC1*-short in both highlanders and lowlanders, we asked whether particular short-associated haplotypes showed evidence of selection in Tibetans and Andeans. We used population branch statistic (PBS) to identify highlander-specific allele-frequency shifts near *MUC1*, comparing Colla v. Maya and Tibetans v. CHB, with Yoruba (YRI) as the shared outgroup (**Methods**). Twenty-one SNPs surrounding *MUC1* had PBS values above the genome-wide 99^th^ percentile in both highlander populations (**Fig. 4b**). These signals were replicated in independent datasets of varying sample sizes from additional Tibetan and Andean highland regions (**Supplementary Figs. 16 and 17).**

A recent selective sweep can produce a local excess of rare variants, reflected by a more negative Tajima’s *D*. We therefore asked whether the shared PBS signal near *MUC1* coincided with this pattern in both highlander populations. In the 50-kb window centred on *MUC1*, Tajima’s *D* was in the lowest 1% of the genome-wide distribution in both Colla (*D* = -2.40) and Tibetans (*D* = -2.39), lower than in their lowland comparators (**Fig. 4c**). XP-CLR, which detects coordinated allele-frequency shifts across linked SNPs, and H12, which measures haplotype homozygosity, showed peaks above the 99^th^ percentile at distinct positions near *MUC1* (**Fig. 4d; Supplementary Fig. 18**). Together with the shared PBS signals, these findings are consistent with convergent selection on standing *MUC1*-short variation in the two highlander populations.

We next used CLUES2 to reconstruct the selective history of the *MUC1*-short haplotype from linked SNPs in highland and lowland populations. Comparing the past 10,000 years with the preceding 10,000 years, we found that estimated selection coefficients rose in Colla and Tibetans and fell in lowlanders (**Methods**). We then refitted the models using time periods after highland-lowland divergence and the establishment of permanent highland settlements. Over the past 5,000 years, selection favored the *MUC1*-short haplotype in Colla (median *s* = +0.048) and Tibetans (+0.036) and acted against it in Maya (-0.028) and CHB (-0.027) (**Fig. 4e**).

We propose two mechanisms that could link *MUC1*-short to higher hemoglobin levels (**Fig. 4f**). First, we hypothesize that *MUC1*-short weakens MUC1-HIF-1α signaling in renal tubules, increasing local oxygen consumption and stimulating HIF-2α-dependent erythropoietin production in neighboring cells^26^. This model connects *MUC1* to *EPAS1*, which encodes HIF-2α and is a major target of selection in Tibetans^6^. Second, the shorter glycosylated domain could alter binding between erythroblast MUC1 and macrophage CD169, changing erythroblast retention and maturation within erythroblastic islands^27,28^. Together, the selection signals and hematological associations identify *MUC1*-short as a candidate for convergent adaptation to high-altitude hypoxia.

### Pleiotropic effects of *MUC1* VNTR

Beyond variation in VNTR length, we identified a linked splicing association that alters the extracellular domain of MUC1. The long-tagging rs4072037-C allele was strongly associated with inclusion of 27 nucleotides encoding 9 amino acids, including 3 glycosylation sites (GTEx, *P* < 5 × 10^-324^; **Supplementary Fig. 19**). To identify the tissues in which these molecular differences might have functional consequences, we examined RNA and protein expression data (**Methods**). Compared with other mucins, *MUC1* showed a broad tissue distribution, with high expression in gastrointestinal, respiratory, urinary and female reproductive epithelia (**Supplementary Fig. 20**).

Given the broad epithelial expression of *MUC1*, we asked whether VNTR length was associated with different phenotypes across organs. We surveyed associations at rs760077 in the UK Biobank, FinnGen, BioBank Japan and the GWAS Catalog using the A allele to indicate *MUC1*-long and T for *MUC1*-short (*r*^2^ = 0.89). We found associations spanning gastrointestinal, respiratory, renal, reproductive, and hematologic phenotypes, revealing a broad functional footprint across organ systems (**Fig. 5**).

**Fig. 5:**
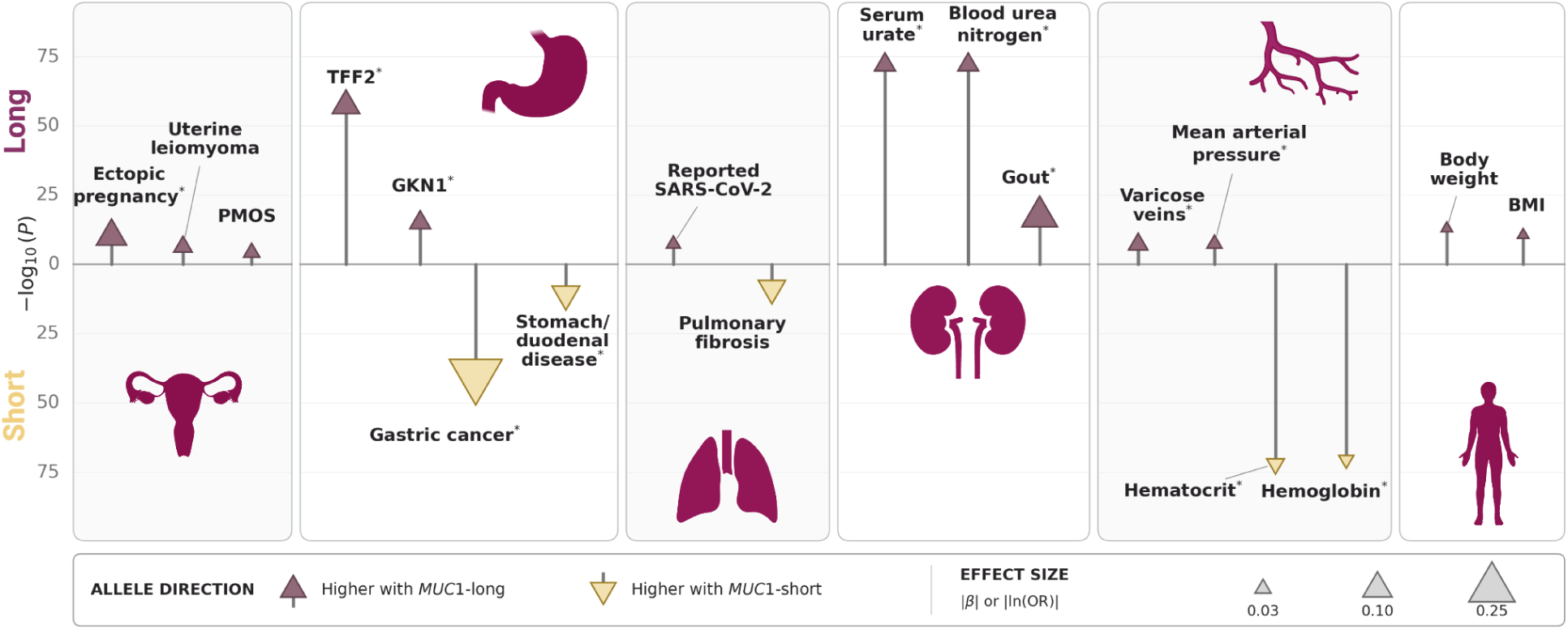
*MUC1* VNTR is linked to pleiotropic effects on human traits. Trait associations for rs760077. Maroon upward and yellow downward arrows indicate higher trait values or risks with *MUC1*-long and *MUC1*-short, respectively. Distance from zero represents -log_10_(*P*); arrowhead size represents |β| or |ln(OR)|. Asterisks mark traits for which rs760077 ranked among the top regional associations. Extreme -log_10_(*P*) values are capped for display. Data sources include FinnGen, UK Biobank, BioBank Japan, the COVID-19 Host Genetics Initiative, and GWAS Catalog. All association metadata are provided in **Supplementary Table 4**.

MUC1 limits mucosal penetration of *H. pylori*, a major cause of gastric cancer^29^. Shorter *MUC1* VNTRs have been associated with *H. pylori* gastritis^30^. In our analyses, *MUC1*-short was strongly associated with increased gastric cancer risk (OR = 1.39, *P* = 1.6 × 10^-40^; **Fig. 5**). Moreover, the highest global gastric cancer incidence occurred in populations with the highest *MUC1*-short allele frequencies (**Supplementary Fig. 21**). *MUC1*-long was associated with higher levels of TFF2 (β = 0.088, *P* = 5.4 × 10^-58^) and GKN1 (β = 0.051, *P* = 9.3 × 10^-16^), proteins implicated in gastric mucosal integrity^31^. These associations link *MUC1*-short to increased gastric cancer susceptibility and support a model in which shorter glycosylated domains compromise mucosal protection.

MUC1 also interacts with several viral and bacterial pathogens in the lungs (**Supplementary Fig. 22**). *MUC1*-long showed nominal associations with lower risks of influenza (β = -0.021, *P* = 9.4 × 10^-3^) and other infections, including salmonellosis, tuberculosis and fungal infections (*P* = 0.0045-0.042). These directions are consistent with experiments showing that longer synthetic mucin-like polymers more effectively block viral access to host receptors^32,33^, suggesting that a longer MUC1 contributes to a thicker barrier affecting infection susceptibility. However, *MUC1*-long was also associated with increased reported SARS-CoV-2 infection (β = 0.023, *P* = 4.7 × 10^-8^), indicating that the consequences for infection susceptibility depend on the pathogen and host genetic context^34,35^.

The protection of *MUC1*-long is accompanied by pleiotropic effects in other organs. Long alleles were associated with increased ectopic pregnancy risk (β = 0.107, *P* = 8.2 × 10^-11^; **Fig. 5**), notable given MUC1’s role in embryo implantation^36^. Other suggestive reproductive associations extended to leiomyoma (β = 0.04, *P* = 4.7 × 10^-7^) and polyendocrine metabolic ovarian syndrome (β = 0.031, *P* = 5.4 × 10^-5^), with weak evidence for preeclampsia (β = 0.81, *P* = 1.4 × 10^-3^). We also recovered established associations linking *MUC1*-long to adverse renal traits and *MUC1*-short to higher hemoglobin levels^11^ (β = 0.026 to 0.148, all *P* ≤ 5.2 × 10^-18^). Additional vascular associations for *MUC1*-long included higher mean arterial pressure (β = 0.027, *P* = 3.9 × 10^-8^) and greater varicose vein risk (OR = 1.045, *P* = 6.3 × 10^-8^) (**Fig. 5**).

*MUC1* lies within a gene-dense locus, where rs760077 causes a missense in the *MTX1* gene, resulting in a serine-to-threonine substitution (**Supplementary Fig. 23**). Functional impact models, including AlphaMissense, predicted this mutation to be benign (0.09; benign scores < 0.34). To fine-map this locus, we measured how strongly nearby SNPs were linked with short or long VNTR backgrounds (SNP-VNTR LD). We then tested whether higher LD corresponded to smaller association *P*-values, expected if VNTR length were causal (**Methods**). Across 18 traits, association strength closely tracked SNP-VNTR LD (med. linear *R*^2^ = 0.75), and rs760077 ranked in the top three strongest associations for 12 traits (**Supplementary Fig. 24**).

Across multiple traits, the *MUC1*-medium tag SNP showed effects in the same direction as *MUC1*-long but smaller in magnitude (**Supplementary Fig. 25; Methods**). Together with the correspondence between SNP-VNTR LD and association strength, these intermediate effects implicate VNTR length as the likely causal driver of several previously reported GWAS signals at the *MUC1* locus. Since longer alleles encode more O-glycosylation sites per MUC1 molecule, it follows that the dosage of glycosylation may help explain the graded effects for many of these traits. More broadly, the physiological benefits and disease risks associated with both long and short alleles suggest that pleiotropic trade-offs help maintain extensive *MUC1* repeat variation.

## Discussion

Environmental context can alter the effects of genetic variation on human traits^37^. MUC1 sits at the interface of epithelia and the environment, making its VNTR a natural target for selection as ecological conditions change. Our reconstruction of *MUC1* evolution suggests that hypoxia at high-altitude settlements and zoonotic spillover following livestock domestication favored different VNTR lengths. Furthermore, MUC1’s broad epithelial expression and pleiotropic functional roles may underlie trade-offs across organ systems (**Fig. 6**).

**Fig. 6:**
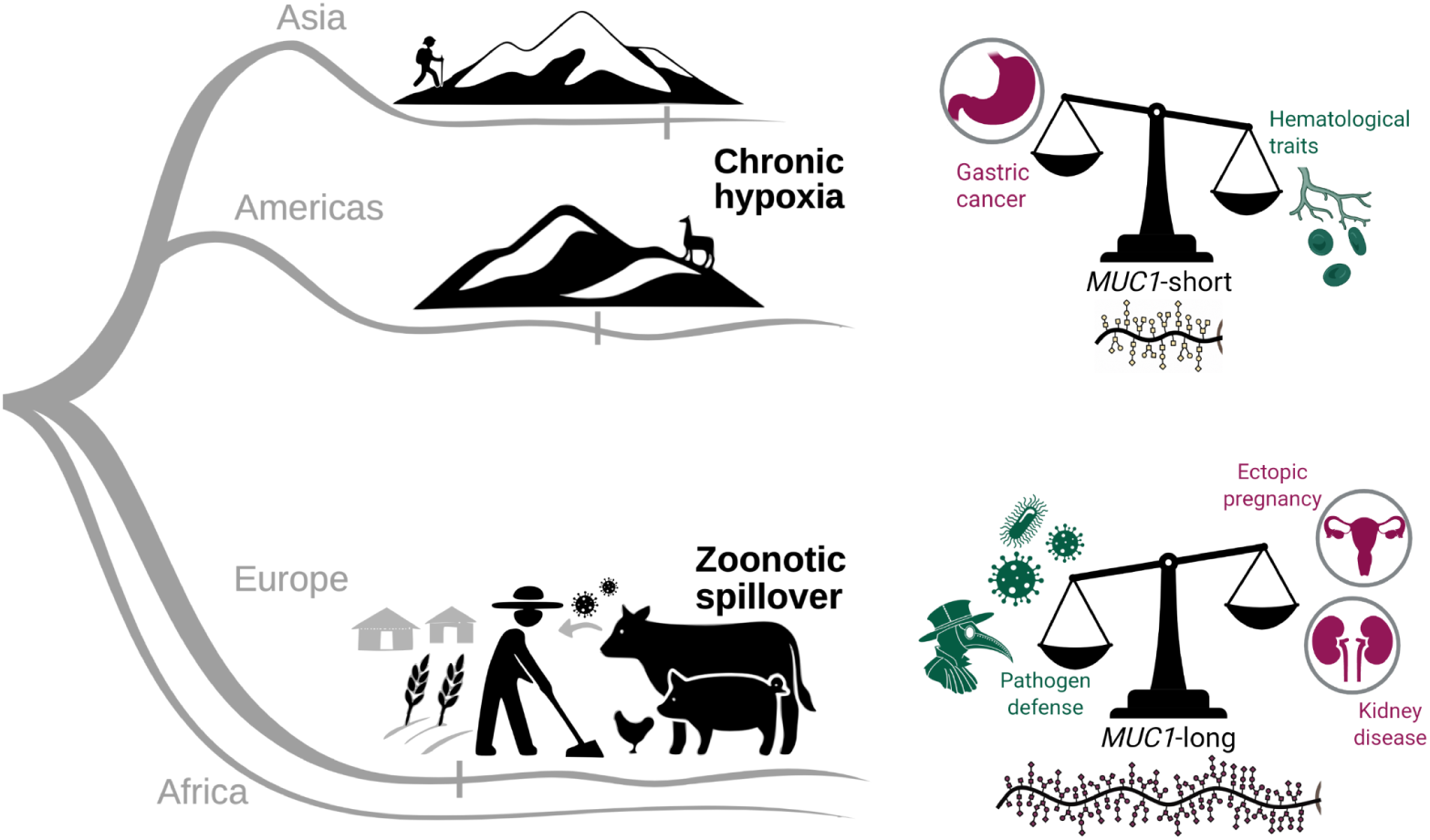
Evolutionary trade-offs at the *MUC1* VNTR. Schematic illustrating how ecological shifts may produce trade-offs in *MUC1* VNTRs. In Europe, animal husbandry and denser settlements increased zoonotic pathogen exposure, favoring *MUC1*-long through enhanced pathogen defense, with a trade-off of increased risks of renal and reproductive disorders. In Andean and Tibetan highlanders, chronic hypoxia may have favored *MUC1*-short through higher hemoglobin levels, with a trade-off of increased gastric cancer risk.

*MUC1* VNTR’s high mutation rate generates length variation in the encoded glycosylated domain, raising the possibility that repeat turnover helps mucus barrier defenses keep pace with pathogen evolution, consistent with “Red Queen” coevolution. During the agricultural revolution, denser settlements and animal husbandry reshaped human exposure to pathogens, creating new opportunities for spillover^24,38^. The timing of positive selection on *MUC1*-long coinciding with increased zoonosis suggests that this ecological change altered the value of an expanded glycosylated barrier across epithelial entry points. Evidence of selection on other mucin genes and glycosylation pathways places *MUC1* within a broader pattern of immune adaptation over the last 10,000 years^39,40^. Moreover, it implicates animal domestication and subsequent zoonotic pandemics as massive ecological drivers that have reshaped the human mucus barrier.

Indigenous American agriculture developed without the cattle, sheep, goats, and pigs central to Eurasian farming, creating distinct histories of animal contact, settlement strategies, and pathogen exposure^41^. If livestock-associated spillover favored *MUC1*-long in Europe, these differences may have limited its selective advantage in the precolonial Americas. European colonization later transformed pathogen exposure, raising the possibility that the high frequency of *MUC1*-short in the Americas led to increased susceptibility to newly introduced zoonotic infections.

Parallel selection in Andean and Tibetan highlanders on hemoglobin-associated *MUC1*-short suggests that these haplotypes were independently favored under hypoxia. This contrasts with selection on *EPAS1* variants associated with lower hemoglobin levels in Tibetans^6^, and could reflect balancing the earlier need for oxygen-carrying capacity against later risk of chronic mountain sickness. More broadly, this demonstrates that fitness effects of MUC1 length are environment dependent, with improved oxygen delivery potentially outweighing reduced pathogen protection and greater gastric cancer risk under chronic hypoxia (**Fig. 6**).

The benefits of an expanded barrier seem to come at a cost across organ systems, consistent with trade-offs producing antagonistic pleiotropy^7,42^. *MUC1*-long combines enhanced protection from *H. pylori* resulting in lower gastric cancer risk, with higher risks of renal and reproductive disorders, suggesting that benefits at one epithelial surface carry costs elsewhere (**Fig. 6**). Further, MUC1’s role in regulating embryo implantation provides a potential link between barrier properties and reproductive fitness^36,43^. The selective advantage of repeat expansion may therefore depend on a balance between broad pathogenic protection across tissues and costs to other physiological functions.

Resolving *MUC1*’s VNTR may also improve disease risk prediction, prognosis, and personalized medicine. For example, the association of *MUC1*-long with ectopic pregnancy raises the question of whether VNTR length influences implantation or predicts outcomes during *in vitro* fertilization. In cancer, different lengths and glycosylation could alter tumor immune evasion and responses to targeted therapies^14,15^. Future work mapping O-glycosylation sites and glycan structures across repeat copy number configurations, including sialic acids involved in pathogen recognition, could identify biomarkers and clarify how length influences molecular function^44,45^.

The evolution of *MUC1* connects a changing environment to a changing human surface. Other members of the human mucinome^46^ are natural next targets for the framework outlined in this study. By tracing *MUC1* repeat variation from its mutational origins through selection to present-day disease associations, we establish a precedent for highly mutable VNTRs as drivers of rapid adaptation to ecological shifts, with pleiotropic trade-offs helping sustain allelic hypervariation. The legacy of these adaptations persists both in the defenses that protect us and in the vulnerabilities that remain.

## Methods

The principal methods are described below. Additional technical details, method references, validation procedures and sensitivity analyses are provided in the **Supplementary Methods**.

### Human long-read datasets, VNTR annotation, mammalian sequence conservation

We compiled haplotype-resolved long-read assemblies from 416 individuals across five sequencing initiatives, including the Human Genome Structural Variation Consortium (HGSVC), Human Pangenome Reference Consortium (HPRC), Chinese Pangenome Consortium (CPC), Arab pangenome reference, and Japan-Saudi Arabia pangenome project (**Supplementary Fig. 26**). The *MUC1* VNTR was annotated using VAMOS v2.1.5 and the v3.0 motif catalogue^47,48^, with the locus defined relative to CHM13 (chr1:154,328,098-154,330,614). We retained 822 haplotypes with complete VAMOS annotations. For each haplotype, we calculated repeat copy number by counting the annotated repeat units and recorded their motif identities and order. Before downstream analyses, we corrected recurrent homopolymer sequencing errors in the VNTR motif annotations (**Supplementary Fig. 27**). We defined four length-groups based on the copy number distribution and the motif patterns visible when haplotypes were ordered by repeat count (**Fig. 1b,c**). We classified alleles as short (21-55 repeats), medium (56-67), long (68-89), or extreme (>100). Motif-resolved VNTR architectures were visualized using [tryvamos](https://github.com/ChaissonLab/vamos). Assembly consortia sources and sample metadata are provided in **Supplementary Table 1** and detailed annotation and error correction in the **Supplementary Methods**.

To assess sequence conservation across the *MUC1* coding exons, we calculated pairwise nucleotide identity among 83 human HPRC haplotypes at each exon outside the VNTR. For the mammalian comparison, we used the UCSC hg38 100-way vertebrate Multiz alignment and calculated, at each position, the percentage of callable sequences from 44 nonhuman mammals that matched the human reference base. We independently determined VNTR copy number from long-read reference assemblies for 34 nonhuman mammals (**Fig. 1e**).

### Pangenome-based VNTR genotyping and SNP tagging

We optimized a diverse *MUC1* pangenome reference panel (**Supplementary Methods**) from long-read-resolved haplotypes that spanned all four VNTR length-groups across ancestries. We used LociTyper^49^ to genotype the VNTR in high-coverage short-read genomes from the 1000 Genomes Project (1kGP). For each inferred allele, we obtained the repeat copy number and length-group from its matched reference haplotype. We assessed length-group concordance in individuals with both short-read and long-read genotypes (**Supplementary Fig. 4**). LociTyper returned callable genotypes for 2,489 of 2,504 individuals across 26 populations. We used the resulting 4,978 alleles to calculate length-group frequencies within each population.

We assessed linkage disequilibrium (LD) between nearby SNPs and *MUC1* VNTR length in 195 HPRC individuals with long-read assemblies and 2,489 1000 Genomes Project individuals genotyped with LociTyper. We grouped short with medium alleles and long with extreme alleles based on their clustering in the flanking SNP phylogeny (**Fig. 2c**). We estimated SNP-VNTR LD from phased haplotypes in HPRC and from diploid genotypes (LociTyper) in the 1000 Genomes Project. In both datasets, rs760077-T tagged the short/medium background and rs760077-A tagged the long/extreme background (*r*^2^ = 0.89; **Supplementary Fig. 5**). We used rs760077 as a proxy for VNTR background in datasets lacking direct VNTR genotypes. The exonic *MUC1* variant rs4072037-C also tagged long/extreme alleles (*r*^2^ = 0.84). We also identified rs141942982-T as a tag for *MUC1*-medium alleles (European, *r*^2^ = 0.80). **Supplementary Table 1** lists the tag SNPs, the VNTR length groups they tag, and the cohort- and population-specific LD estimates.

### VNTR motif composition, mutation rate, and comparison across primates

We compared VNTR motif composition across 452 phased HPRC haplotypes from 226 individuals. For each haplotype, we calculated the relative frequency of each of the eight variable motifs by dividing its count by the summed count of all eight. We applied a square-root (Hellinger) transformation to these frequencies and performed principal component analysis using `prcomp` in R (**Fig. 2b**). We summarized differences among length-groups using Euclidean distances between their mean profiles across all eight transformed motif frequencies. Robustness was assessed using alternative transformations, leave-one-motif-out analyses, population-adjusted models and 4,000 individual-level bootstrap replicates, retaining both haplotypes from each sampled individual.

We used locus-specific mutation-rate estimates from the genome-wide tandem-repeat analysis of Gu et al.^48^. These estimates capture insertions, deletions and substitutions of repeat motifs. To assess the relative mutability of *MUC1*, we calculated the percentile rank of its estimated rate, expressed as motif changes per repeat unit per generation, among the exonic VNTRs evaluated in that study (**Fig. 2d**). We aligned *MUC1* sequences from 32 long-read assemblies representing 19 nonhuman primate species to human CHM13 to identify the orthologous VNTR boundaries. We annotated repeat units with VAMOS using the human motif catalogue and compared repeat copy numbers with those of 452 human HPRC haplotypes (**Fig. 2a**).

### Phylogenetic analysis

Starting with 452 phased HPRC haplotypes, we used two 2-kb boundary sequences to identify and extract the linkage disequilibrium (LD) block encompassing *MUC1* and aligned the extracted sequences with MAFFT v7.526. We constructed a haplotype network by applying neighbor joining to pairwise differences at 252 fully called biallelic SNPs. The resulting unrooted tree had 53 tips, each representing a SNP pattern observed in at least two haplotypes (**Fig. 2c**). We also used IQ-TREE v3.1.3 to infer a maximum-likelihood tree from the full LD-block alignment of 452 human haplotypes and three chimpanzee haplotypes, using the chimpanzee haplotypes as the outgroup (**Supplementary Fig. 8b**). We annotated the trees with VNTR length-group and population after inference.

### MUC1 expression, splicing, protein reconstruction, and glycosylation prediction

We examined consensus *MUC1* RNA expression and immunohistochemistry-based protein expression across 15 tissue groups using the Human Protein Atlas^50^. We also compared median RNA expression of *MUC1* and 12 other mucin genes across 41 GTEx tissues^51^ (**Supplementary Fig. 20**). We examined GTEx splicing quantitative trait locus (sQTL) data for *MUC1*, focusing on rs4072037 and the linked VNTR-tagging variant rs760077. In lung, we plotted normalized intron-excision ratios by rs4072037 genotype and examined alternative splice acceptors at the 5′ end of exon 2 that determine inclusion of a 27-nucleotide segment encoding nine amino acids (**Supplementary Fig. 19**).

We used Tiberius^52^ to guide reconstruction of VNTR-containing *MUC1* coding sequences from HPRC assemblies. We used NetOGlyc^53^ to predict O-glycosylation sites across exon 2. We quantified the relationship between these measures using Pearson correlation and linear regression for 439 HPRC haplotypes with both measurements. We plotted corresponding values for 25 nonhuman primate assemblies alongside the human data (**Supplementary Fig. 9**).

### MUC1 genotyping in archaic and ancient humans

We used the same LociTyper pangenome reference haplotypes as in the 1000 Genomes Project analysis to genotype the *MUC1* VNTR in high-coverage genomes from the Altai, Chagyrskaya D and Vindija 33.19 Neanderthals, the Denisova 3 Denisovan, and the early modern humans Ust’-Ishim and Peștera Muierii 1. We assigned resolved alleles to the length-groups defined for present-day humans (**Fig. 3a and Supplementary Table 2**). For the four archaic genomes, we compared flanking SNP profiles with those of present-day haplotypes carrying long-read-resolved VNTR alleles. In a broader panel of archaic and early modern humans, we used callable rs760077 genotypes to distinguish the long/extreme-associated A allele from the short/medium-associated T allele.

### Reconstruction of historical allele frequencies

We reconstructed the frequency history of the long-associated rs760077-A allele from phased African, European, East Asian and South Asian haplotypes in the 1000 Genomes Project. For each population, we used Relate v1.2.4^54^ to infer genealogies across a 10-Mb interval centred on rs760077. We sampled 200 sets of branch lengths at the focal SNP and inferred allele-frequency trajectories with CLUES2^55^, assuming constant selection, additive effects (*h* = 0.5) and 28 years per generation. We report posterior means and 95% credible intervals over the past 80,000 years (**Fig. 3b**).

We estimated ancient rs760077-A frequencies directly from 1,835 individuals sampled across Europe, Anatolia and the Eurasian Steppe over the past 12,000 years (AADR v66 2M^56^; **Fig. 3c**). Each pseudohaploid call contributed one allele and each diploid call two. We plotted frequencies in centred 3,000-year windows at 250-year intervals with 95% Wilson confidence intervals (**Fig. 3e**). We tested the temporal trend by individual-level binomial regression and compared genotype-independent archaeological groups defined using curated archaeological labels after adjustment for sample age (**Fig. 3d**).

### Testing for selection during the European Holocene

We tested for selection on rs760077-A using CLUES2, jointly analysing present-day European genealogies and ancient allele observations over the past 10,000 years. We combined 200 sets of branch lengths sampled from the local Relate genealogy of 503 present-day Europeans with dated AADR calls from 1,822 ancient individuals. Pseudohaploid and diploid calls entered the model as allele and genotype likelihoods, respectively. We used the 1000 Genomes autosomal coalescence-rate model, assumed additive effects (*h* = 0.5) and 28 years per generation, and compared constant selection with neutrality (*s* = 0) using a likelihood-ratio test with one degree of freedom (**Fig. 3e**).

To test whether selection strength changed during the Holocene, we combined the same ancient allele observations with a local genealogy inferred from present-day European populations. We compared a constant-selection model with nine two-epoch models, each allowing the selection coefficient to differ before and after a fixed date. Candidate dates ranged from 1 to 9 ka at approximately 1,000-year intervals. We ranked models by Akaike information criterion (AIC) and identified dates within two AIC units of the best-fitting model. We compared each two-epoch model with constant selection using a likelihood-ratio test with one degree of freedom and applied Holm correction across the nine tests.

### Ancestry- and relatedness-adjusted analysis

We tested whether rs760077-A increased in frequency over time after accounting for relatedness and ancestry using the binomial mixed-model framework of Akbari et al.^22^ implemented in PQLseqPy v0.1.2. The analysis included 1,383 ancient individuals from the primary AADR cohort with available genome-wide genotypes and 503 European 1000 Genomes individuals. Pseudohaploid calls contributed one observed allele and diploid calls two, yielding 2,435 allele copies. We modelled rs760077-A counts as a function of sampling time, with random-effect covariance proportional to a genetic relatedness matrix constructed from genome-wide variants excluding chromosome 1. We fitted the model with relatedness alone and then with three-way or four-way qpAdm ancestry proportions representing western hunter-gatherer, early European farmer and Steppe-associated ancestry, or four-way proportions distinguishing Anatolian farmer, eastern and western hunter-gatherer, and Iranian/Caucasus-related ancestry (**Fig. 3f**). We scaled time as − *a*/(2 × 29), where *a* is sample age in years before present, so that the temporal slope estimates the per-generation selection coefficient. For **Fig. 3g**, we extended the three-way ancestry-adjusted model to estimate separate slopes for 10.8-6, 6-3 and 3-0 ka while keeping the fitted allele frequency continuous. We tested differences between adjacent slopes using their estimated covariance and report two-sided Wald P values and 95% confidence intervals.

### Zoonotic pathogen detection in ancient Eurasia

We compared the timing of selection on rs760077-A in Europe with the Eurasian record of zoonotic pathogen detections reported by Sikora et al.^25^. Within each sliding window of 21 individuals ordered by age, the authors divided the number of zoonotic pathogen detections by the total number of possible sample-species combinations across all 258 microbial species. We extracted the fitted Bayesian trajectory and its 95% credible interval from their Fig. 5b and plotted them on the same time axis as our period-specific selection estimates (**Fig. 3g,h**).

### High-altitude population datasets, VNTR genotyping, and local ancestry analysis

We obtained rs760077-T allele frequencies for Tibetan and Quechua Andean populations from the HiLand Resource^57^. To estimate VNTR length-group frequencies, we applied LociTyper to published whole-genome sequences from 33 Tibetan and 62 Aymara-Andean individuals^58–60^ (**Fig. 4a**). The primary selection analyses compared 19 Colla^61^ with 21 Maya from the Human Genome Diversity Project (HGDP) and 33 Tibetans with 102 Han Chinese from Beijing (CHB). Additional Andean comparisons included Aymara and Quechua highlanders genotyped on SNP arrays, with Wichí lowlanders as a comparator. We repeated the Tibetan analysis in a larger panel of 1,001 Tibetans^62^. We matched SNPs across datasets by GRCh37 chromosome, position and allele pair.

To assess whether rs760077-A frequency tracked genome-wide ancestry, we used supervised ADMIXTURE on chromosomes 2-22 and compared allele frequency with mean combined European and African ancestry across four populations (Colla, Maya, PEL and MXL). For local ancestry in Colla and Maya, we phased chromosome 1 with Beagle 5.5 and used RFMix v2.03-r0^63^, with Karitiana and Suruí, CEU and YRI as Indigenous American, European and African references, respectively. We excluded the *MUC1* interval and its tag SNPs from ancestry inference, assigned ancestry at rs760077 from concordant high-confidence flanking calls and tabulated observed alleles by local ancestry (**Supplementary Fig. 15** and **Supplementary Table 3**). The **Supplementary Methods** list the source publication for each cohort and specify which populations were included in each comparison.

### Population branch statistic analysis

We calculated the population branch statistic (PBS) at each SNP for Colla relative to Maya and for Tibetans relative to CHB, using Yoruba (YRI) as the outgroup in both comparisons. We estimated pairwise differentiation using Hudson’s *F_ST_* and transformed it as *T* = −ln(1 − *F_ST_*). Within MUC1 and its 50-kb flanks, we classified a SNP as a shared outlier if it exceeded the 99^th^ percentile of each highland population’s autosomal PBS distribution and the same allele was more frequent in both highland populations than in their respective lowland comparators. We annotated these SNPs using published associations with hemoglobin and hematocrit (**Fig. 4b** and **Supplementary Table 3**).

### Tests for selection in high-altitude populations

We calculated Tajima’s *D*^64^ and nucleotide diversity (π), measured as the mean number of pairwise nucleotide differences per window, in a 50-kb window centred on *MUC1* (**Fig. 4c**). We retained all 19 Colla and 33 Tibetans and, in each of 200 replicates, sampled 19 of 21 Maya and 33 of 102 CHB. For each population, we ranked Tajima’s *D* at *MUC1* against nonoverlapping 50-kb windows across all 22 autosomes, excluding the surrounding region. We used XP-CLR^65^ to identify coordinated allele-frequency differences across linked SNPs near *MUC1* (**Fig. 4d**). Using the full Colla-Maya and Tibetan-CHB cohorts, we scanned chromosome 1 in 20-kb windows at 1-kb intervals, treating the highland population as the target in each comparison. Shared outlier windows exceeded the 99^th^ percentile threshold in both comparisons, with each threshold calculated from chromosome 1 windows outside the *MUC1* region.

We used Relate and CLUES2 to estimate selection coefficients at linked SNPs near *MUC1* in Colla, Maya, Tibetans and CHB (**Fig. 4e**). We compared selection over two epochs spanning the past 20,000 years, assuming 28 years per generation and a fixed boundary at approximately 5ka in both regional comparisons. This boundary postdates evidence of regional population differentiation in the Andes and on the Tibetan Plateau and predates European contact in the Americas. We oriented coefficients to the short-associated allele at each SNP and calculated Δ*s* as the recent coefficient minus the earlier coefficient. We plotted individual SNP estimates and the median across eligible markers for each population and epoch.

### Identification and fine-mapping of *MUC1* trait associations

We compiled published GWAS summary statistics from UK Biobank, FinnGen, BioBank Japan, the COVID-19 Host Genetics Initiative and studies indexed in the NHGRI–EBI GWAS Catalog. We used rs760077 for the 18 presented traits. We aligned effect estimates to the tagged VNTR background by reversing the sign of β or taking the reciprocal of the odds ratio as required. We retained study-reported significance and distinguished genome-wide significant associations (*P* < 5 × 10^-8^) from selected exploratory associations. Study, ancestry, sample size, allele and effect information are provided in **Supplementary Table 4**.

For traits with regional GWAS summary statistics, we used an LD-based fine-mapping approach^66^ to assess whether SNP association strength (−log₁₀ P) increased with the strength of LD (*r*^2^) between each SNP and carriage of a long or extreme *MUC1* VNTR allele. After harmonizing genome builds, we matched regional GWAS variants to SNP–VNTR *r*^2^ estimates by position and allele pair. We used East Asian LD estimates for the BioBank Japan analyses and European estimates for the remaining analyses. For each trait, we regressed −log₁₀(*P*) on SNP–VNTR *r*^2^ and calculated Spearman’s rank correlation. We used regression *R*^2^ and Spearman’s ρ as descriptive summaries because association statistics at linked SNPs are correlated.

To distinguish medium- and long-enriched haplotypes relative to a common short-enriched background, we jointly estimated the effects of rs141942982-T and rs760077-A for 16 traits. We used marginal effect estimates and allele frequencies from the same GWAS and ancestry stratum for both tags, together with signed reference LD. We tested the difference between the two adjusted effects using their estimated covariance and a two-sided Wald test (**Supplementary Fig. 25** and **Supplementary Table 4**).

We annotated regional SNPs with allele-matched CADD v1.7 PHRED scores^67^ on GRCh38 and examined variants strongly tagging the long/extreme background (*r*^2^ ≥ 0.70 in either reference panel). For rs760077, which encodes p.Ser63Thr in *MTX1*, we assessed the substitution with AlphaMissense^68^, obtained its AlphaGenome Variant Impact PHRED score and compared its mammalian GPN-Star score with the distribution for benchmark missense controls.

## Data Availability

The original datasets analyzed in this study are cited in the manuscript and are available through their respective repositories, subject to applicable access requirements. The study-generated figure data and analysis code will be made available after peer review.

## Artificial Intelligence Disclosure

We used ChatGPT Pro (OpenAI) to help write and refine code for analysis, figure visualization, and to assist with manuscript text grammar and syntax. All underlying study data came from the sources described in the Methods, and none were AI-generated. The authors made the analytical decisions, interpreted the findings, and take responsibility for the results.

## Data and code availability

The **Supplementary Methods** list the sources of the published datasets analyzed in this study, along with the software versions and analysis parameters used. The **Supplementary Tables** provide some of the data underlying the figures. The remaining figure data and the custom scripts used for data processing, statistical analysis, and figure generation will be made publicly available in the project repository upon publication of the peer-reviewed article.

## Acknowledgements

We thank Dr. Charikleia Karageorgiou for carefully reading the manuscript and suggesting revisions that improved it. We thank Dr. Vincent Lynch for early discussions and members of the Gokcumen and Malaker laboratories for their constructive feedback throughout the project. We are grateful to the participants and investigators of FinnGen, UK Biobank, BioBank Japan, the 1000 Genomes Project, GTEx, and the COVID-19 Host Genetics Initiative. We also thank the communities and researchers who contributed the Andean and Tibetan datasets, the Human Pangenome Reference Consortium (funded by the National Human Genome Research Institute), and the teams that generated and curated the other datasets used in this study.

## Author Contributions

P.P. conceived, designed, and led the study, and integrated the population genetic, ancient genomic, evolutionary, and phenotypic analyses. P.P. prepared the figures and wrote the manuscript. B.G. and M.J.P.C. annotated VNTRs and conducted mutation-rate analysis. C.B. optimized VNTR genotyping, managed genomic data downloads, and genotyped highlander datasets. R.C. reconstructed coding sequences and analyzed predicted O-glycosylation. O.G. contributed to early discussions of the study, suggested analyses, and provided access to computing resources. S.A.M. supervised the project, interpreted the findings, and revised the manuscript’s text and structure. All authors contributed edits and approved the final manuscript.

## References

1. Yılmaz, F. et al. Reconstruction of the human amylase locus reveals ancient duplications seeding modern-day variation. Science 386, eadn0609 (2024).

2. Bolognini, D. et al. Recurrent evolution and selection shape structural diversity at the amylase locus. Nature 634, 617–625 (2024).

3. Klunk, J. et al. Evolution of immune genes is associated with the Black Death. Nature 611, 312–319 (2022).

4. Tishkoff, S. A. et al. Convergent adaptation of human lactase persistence in Africa and Europe. Nat. Genet. 39, 31–40 (2007).

5. Fumagalli, M. et al. Signatures of environmental genetic adaptation pinpoint pathogens as the main selective pressure through human evolution. PLoS Genet. 7, e1002355 (2011).

6. Huerta-Sánchez, E. et al. Altitude adaptation in Tibetans caused by introgression of Denisovan-like DNA. Nature 512, 194–197 (2014).

7. Benton, M. L. et al. The influence of evolutionary history on human health and disease. Nat. Rev. Genet. 22, 269–283 (2021).

8. Collins, R. L. & Talkowski, M. E. Diversity and consequences of structural variation in the human genome. Nat. Rev. Genet. 26, 443–462 (2025).

9. Pajic, P. & Gokcumen, O. Evolutionary balancing of genetic consequence and innovation in mammals through variable number tandem repeats. Genome Biol. Evol. 18, evaf250 (2026).

10. Pajic, P. et al. A mechanism of gene evolution generating mucin function. Sci Adv 8, eabm8757 (2022).

11. Mukamel, R. E. et al. Protein-coding repeat polymorphisms strongly shape diverse human phenotypes. Science 373, 1499–1505 (2021).

12. Plender, E. G. et al. Structural and genetic diversity in the secreted mucins MUC5AC and MUC5B. Am. J. Hum. Genet. 111, 1700–1716 (2024).

13. Villanea, F. A. et al. The MUC19 gene: An evolutionary history of recurrent introgression and natural selection. Science 389, eadl0882 (2025).

14. Paszek, M. J. et al. The cancer glycocalyx mechanically primes integrin-mediated growth and survival. Nature 511, 319–325 (2014).

15. Wagner, C. E., Wheeler, K. M. & Ribbeck, K. Mucins and Their Role in Shaping the Functions of Mucus Barriers. Annu. Rev. Cell Dev. Biol. 34, 189–215 (2018).

16. Fowler, J. C., Teixeira, A. S., Vinall, L. E. & Swallow, D. M. Hypervariability of the membrane-associated mucin and cancer marker MUC1. Hum. Genet. 113, 473–479 (2003).

17. Adam, C. L., Rocha, J. L., Sudmant, P. H. & Rohlfs, R. V. Tandem repeat variation within and between species reveals signatures of selection in humans and chimpanzees. bioRxiv 2026.01.20.700717 (2026) doi:10.64898/2026.01.20.700717.

18. Aguado, W. D. et al. Multiscale structural evolution of proline-rich protein genes shapes primate salivary defenses. Mol. Biol. Evol. 43, msag224 (2026).

19. Nason, R. et al. Display of the human mucinome with defined O-glycans by gene engineered cells. Nat. Commun. 12, 4070 (2021).

20. Sasani, T. A. et al. A family portrait of the genomic factors shaping tandem repeat mutagenesis. bioRxiv 2026.03.06.710071 (2026) doi:10.64898/2026.03.06.710071.

21. Pajic, P. & Gokcumen, O. Evolutionary genetic approaches to analyze mucins. Methods Enzymol. 732, 569–588 (2026).

22. Akbari, A. et al. Ancient DNA reveals pervasive directional selection across West Eurasia. Nature 654, 419–428 (2026).

23. Skoglund, P. & Mathieson, I. Genomic insights into natural selection in recent human history. Nat. Rev. Genet. 27, 935–947 (2026).

24. Jones, B. A. et al. Zoonosis emergence linked to agricultural intensification and environmental change. Proc. Natl. Acad. Sci. U. S. A. 110, 8399–8404 (2013).

25. Sikora, M. et al. The spatiotemporal distribution of human pathogens in ancient Eurasia. Nature 643, 1011–1019 (2025).

26. Chaika, N. V. et al. MUC1 mucin stabilizes and activates hypoxia-inducible factor 1 alpha to regulate metabolism in pancreatic cancer. Proc. Natl. Acad. Sci. U. S. A. 109, 13787–13792 (2012).

27. Rughetti, A. et al. Regulated expression of MUC1 epithelial antigen in erythropoiesis. Br. J. Haematol. 120, 344–352 (2003).

28. Chow, A. et al. CD169^+^ macrophages provide a niche promoting erythropoiesis under homeostasis and stress. Nat. Med. 19, 429–436 (2013).

29. McGuckin, M. A. et al. Muc1 mucin limits both Helicobacter pylori colonization of the murine gastric mucosa and associated gastritis. Gastroenterology 133, 1210–1218 (2007).

30. Vinall, L. E. et al. Altered expression and allelic association of the hypervariable membrane mucin MUC1 in Helicobacter pylori gastritis. Gastroenterology 123, 41–49 (2002).

31. Peterson, A. J. et al. Helicobacter pylori infection promotes methylation and silencing of trefoil factor 2, leading to gastric tumor development in mice and humans. Gastroenterology 139, 2005–2017 (2010).

32. Delaveris, C. S., Webster, E. R., Banik, S. M., Boxer, S. G. & Bertozzi, C. R. Membrane-tethered mucin-like polypeptides sterically inhibit binding and slow fusion kinetics of influenza A virus. Proc. Natl. Acad. Sci. U. S. A. 117, 12643–12650 (2020).

33. Lucas, T. M. et al. Mucin-mimetic glycan arrays integrating machine learning for analyzing receptor pattern recognition by influenza A viruses. Chem 7, 3393–3411 (2021).

34. McAuley, J. L. et al. The cell surface mucin MUC1 limits the severity of influenza A virus infection. Mucosal Immunol. 10, 1581–1593 (2017).

35. Kosmicki, J. A. et al. Genetic risk factors for COVID-19 and influenza are largely distinct. Nat. Genet. 56, 1592–1596 (2024).

36. Marinić, M., Mika, K., Chigurupati, S. & Lynch, V. J. Evolutionary transcriptomics implicates HAND2 in the origins of implantation and regulation of gestation length. Elife 10, e61257 (2021).

37. Namba, S. et al. A cross-population compendium of gene–environment interactions. Nature 651, 688–697 (2026). 10.1038/s41586-025-10054-6.

38. Kocher, A., Krause, J. & Spyrou, M. A. Insights into infectious diseases through ancient pathogen genomics. Nat. Rev. Microbiol. 24, 313–327 (2026).

39. Maravall-López, J. et al. Ancient DNA reveals that natural selection has upregulated the immune system over the last 10,000 years. bioRxiv 2026.04.14.718409 (2026) doi:10.64898/2026.04.14.718409.

40. Chak, B. et al. Genomic signatures of recent human adaptation to the foraging-to-farming transition. *Nat*. Ecol. Evol. 1–17 (2026).

41. Wolfe, N. D., Dunavan, C. P. & Diamond, J. Origins of major human infectious diseases. Nature 447, 279–283 (2007).

42. McVay, K. & Goldberg, A. Trade-offs and human adaptation at the extremes. Science 389, 1191–1192 (2025).

43. Brigos-Barril, E. et al. Genetic trade-offs in fertility and longevity explain the maintenance of disease-associated alleles in humans. *Nat*. Ecol. Evol. 10, 1774–1785 (2026).

44. Barnard, K. N. et al. Modified Sialic Acids on Mucus and Erythrocytes Inhibit Influenza A Virus Hemagglutinin and Neuraminidase Functions. J. Virol. 94, e01567–19 (2020).

45. Lowery, S. C. et al. Glycosite mapping and in situ mass spectrometry imaging of MUC2 glycopeptides via on-slide mucinase digestion. Nat. Commun. 17, 6125 (2026).

46. Malaker, S. A. et al. Revealing the human mucinome. Nat. Commun. 13, 3542 (2022).

## Methods References

47. Ren, J., Gu, B. & Chaisson, M. J. P. vamos: variable-number tandem repeats annotation using efficient motif sets. Genome Biol. 24, 175 (2023).

48. Gu, B., et al. A population-scale map of human tandem repeat composition and mutation dynamics from long-read assemblies. bioRxiv (2024) doi:10.1101/2024.08.07.607105.

49. Prodanov, T. et al. Locityper enables targeted genotyping of complex polymorphic genes. Nat. Genet. 57, 2901–2908(2025).

50. Uhlén, M. et al. Proteomics. Tissue-based map of the human proteome. Science 347, 1260419 (2015).

51. GTEx Consortium. The GTEx Consortium atlas of genetic regulatory effects across human tissues. Science 369, 1318–1330 (2020).

52. Gabriel, L., Becker, F., Hoff, K. J. & Stanke, M. Tiberius: end-to-end deep learning with an HMM for gene prediction. Bioinformatics 40, btae685 (2024).

53. Steentoft, C. et al. Precision mapping of the human O-GalNAc glycoproteome through SimpleCell technology. EMBO J. 32, 1478–1488 (2013).

54. Speidel, L., Forest, M., Shi, S. & Myers, S. R. A method for genome-wide genealogy estimation for thousands of samples. Nat. Genet. 51, 1321–1329 (2019).

55. Vaughn, A. H. & Nielsen, R. Fast and accurate estimation of selection coefficients and allele histories from ancient and modern DNA. Mol. Biol. Evol. 41, msae156 (2024).

56. Mallick, S. et al. The Allen Ancient DNA Resource (AADR) a curated compendium of ancient human genomes. Sci. Data 11, 182 (2024).

57. Zhang W. et al. HiLand Resource: A comprehensive database of highland human populations. Genomics Proteomics Bioinformatics 23, qzaf083 (2025).

58. Crawford, J. E. et al. Natural selection on genes related to cardiovascular health in high-altitude adapted Andeans. Am. J. Hum. Genet. 101, 752–767 (2017).

59. Lindo, J. et al. The genetic prehistory of the Andean highlands 7000 years BP though European contact. Sci. Adv. 4, eaau4921 (2018).

60. Lu, D. et al. Ancestral origins and genetic history of Tibetan highlanders. Am. J. Hum. Genet. 99, 580–594 (2016).

61. Eichstaedt, C. A. et al. Evidence of early-stage selection on EPAS1 and GPR126 genes in Andean high altitude populations. Sci. Rep. 7, 13042 (2017).

62. Zheng, W. et al. Large-scale genome sequencing redefines the genetic footprints of high-altitude adaptation in Tibetans. Genome Biol. 24, 73 (2023).

63. Maples, B. K., Gravel, S., Kenny, E. E. & Bustamante, C. D. RFMix: a discriminative modeling approach for rapid and robust local-ancestry inference. Am. J. Hum. Genet. 93, 278–288 (2013).

64. Tajima, F. Statistical method for testing the neutral mutation hypothesis by DNA polymorphism. Genetics 123, 585–595 (1989).

65. Chen, H., Patterson, N. & Reich, D. Population differentiation as a test for selective sweeps. Genome Res. 20, 393–402 (2010).

66. Farh, K. K.-H. et al. Genetic and epigenetic fine mapping of causal autoimmune disease variants. Nature 518, 337–343 (2015).

67. Schubach, M., Maass, T., Nazaretyan, L., Röner, S. & Kircher, M. CADD v1.7: using protein language models, regulatory CNNs and other nucleotide-level scores to improve genome-wide variant predictions. Nucleic Acids Res. 52, D1143–D1154 (2024).

68. Cheng, J. et al. Accurate proteome-wide missense variant effect prediction with AlphaMissense. Science 381, eadg7492 (2023).

