## Supplementary Figures for "*MUC1* repeat variation links ancient adaptation to trade-offs in modern disease"

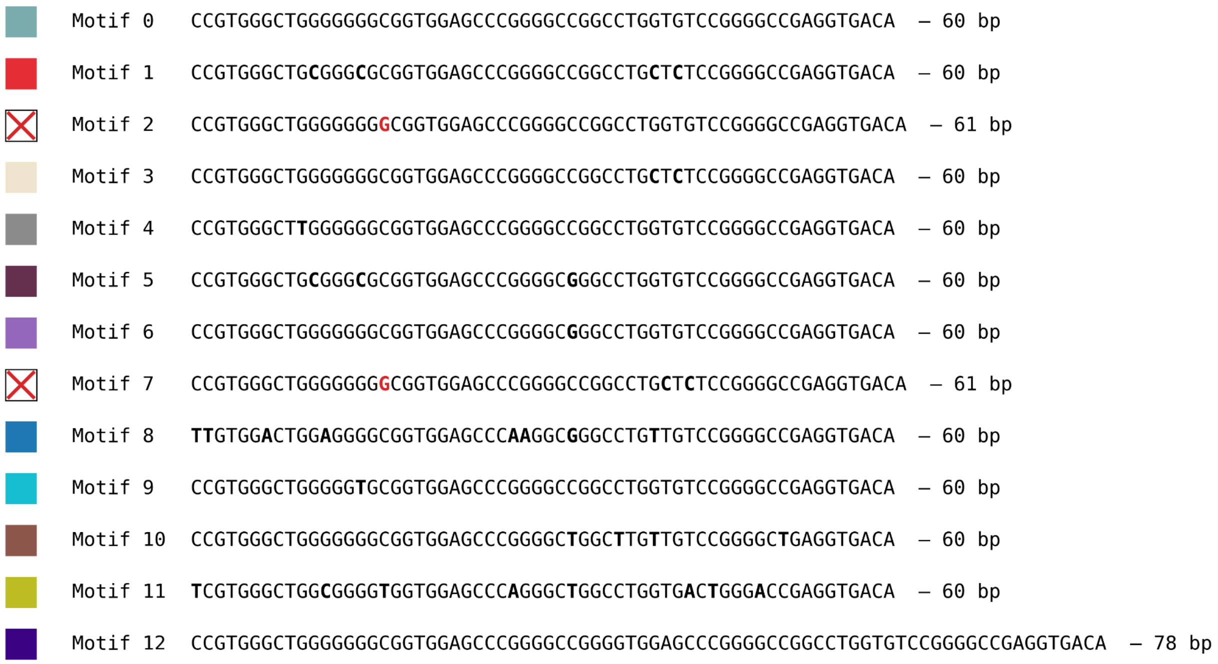


**Supplementary Fig. 1: Analysis of *MUC1* VNTR motifs.** Motif sequences M0-M12 ordered from most to least frequent as called by VAMOS; left-side color swatches correspond to individual repeat units in **Fig. 1**. M2 and M7, which produce false frameshifts that were identified in long-read sequencing data (**Supplementary Methods**) are shown as white boxes with a red X. We reassigned them to M0 and M3, respectively, before counting the 11 distinct motifs. Nucleotide differences relative to M0 are shown in bold for motifs M1-M11. The extra G in each of M2 and M7 is shown in bold red to indicate the homopolymer sequencing error. M0-M7 and M9 vary in copy number across individuals, whereas M8 and M11 have only 1 occurrence, and M10 and M12 are nearly invariant.

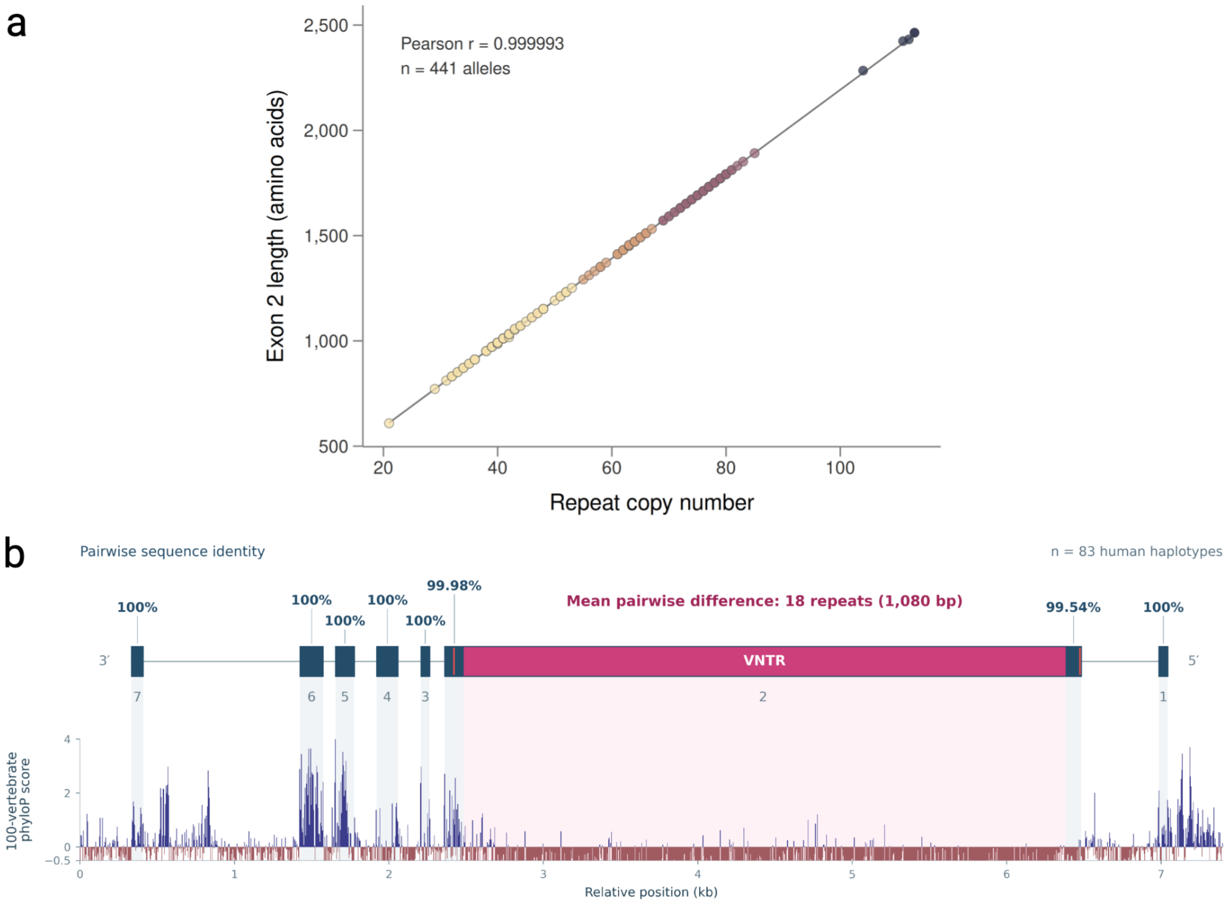


**Supplementary Fig. 2: VNTR expansion and sequence conservation at *MUC1*. a,** Relationship between *MUC1* repeat copy number and exon 2 length, expressed in amino acids, across 441 alleles. Points are colored by allele class: short (yellow), medium (orange), long (mauve) and extreme (navy). The gray line shows the linear regression fit (Pearson’s $r = 0.999993$). **b,** Human coding-sequence conservation and vertebrate evolutionary conservation across *MUC1*. Blue percentages indicate mean pairwise nucleotide identity within the analyzed nonrepeat coding segments across 83 human haplotypes; thin lines link percentages to their corresponding segments, and red marks indicate variable nucleotide positions. The pink region spans the VNTR and adjacent exon 2 sequence. Across these same 83 human haplotypes, the mean pairwise VNTR copy-number difference was 18 repeats, equivalent to 1,080 bp. Shading aligns the gene model with the 100-vertebrate phyloP track below, where positive and negative scores indicate evolutionary conservation and acceleration, respectively. Scores are shown as 4-bp averages.

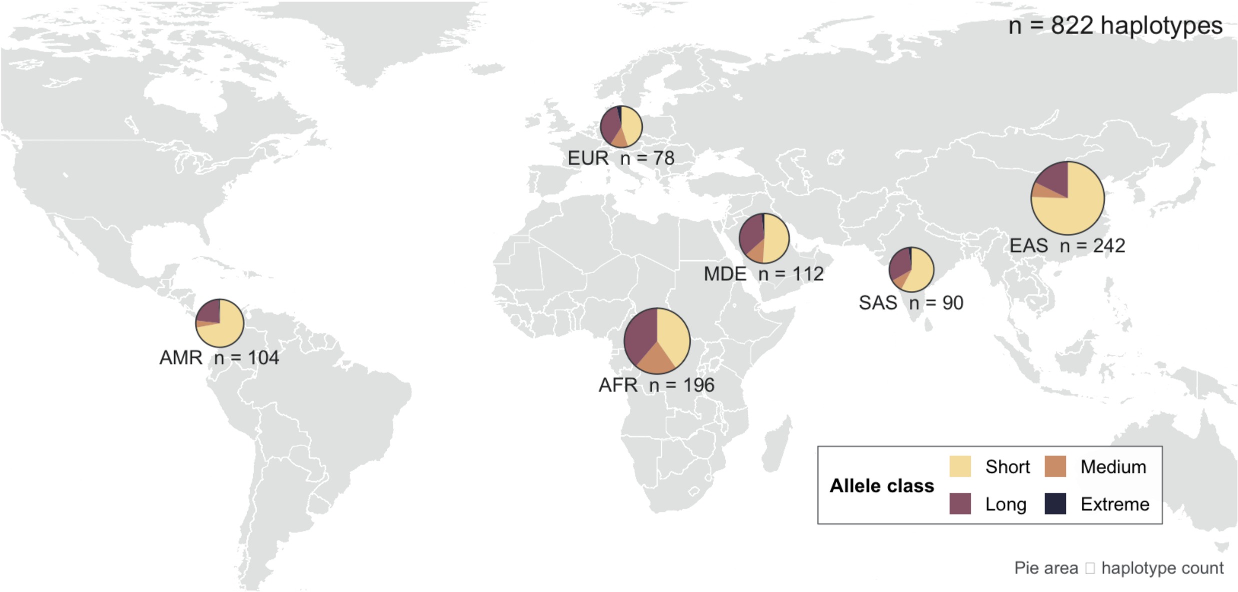


**Supplementary Fig. 3: Global distribution of *MUC1* VNTR length groups in long-read genome assemblies.** Allele-group frequencies are shown for 822 haplotype-resolved long-read human genome assemblies across six superpopulations: African (AFR), admixed American (AMR), East Asian (EAS), European (EUR), Middle Eastern (MDE) and South Asian (SAS). Within each superpopulation, the frequencies of short, medium, long and extreme alleles, respectively, were: AFR (n = 196), 40.3%, 20.9%, 38.8% and 0%; AMR (n = 104), 72.1%, 4.8%, 22.1% and 1.0%; EAS (n = 242), 75.6%, 6.6%, 17.8% and 0%; EUR (n = 78), 44.9%, 14.1%, 37.2% and 3.8%; MDE (n = 112), 50.9%, 12.5%, 34.8% and 1.8%; and SAS (n = 90), 57.8%, 8.9%, 31.1% and 2.2%. Colored sectors indicate *MUC1*-short (21-54 repeats), *MUC1*-medium (55-67 repeats), *MUC1*-long (68-89 repeats) and *MUC1*-extreme (>100 repeats; observed range, 104-116) haplotypes. Pie area is proportional to haplotype count. Pie locations indicate broad superpopulation regions and do not represent precise sample-collection coordinates.

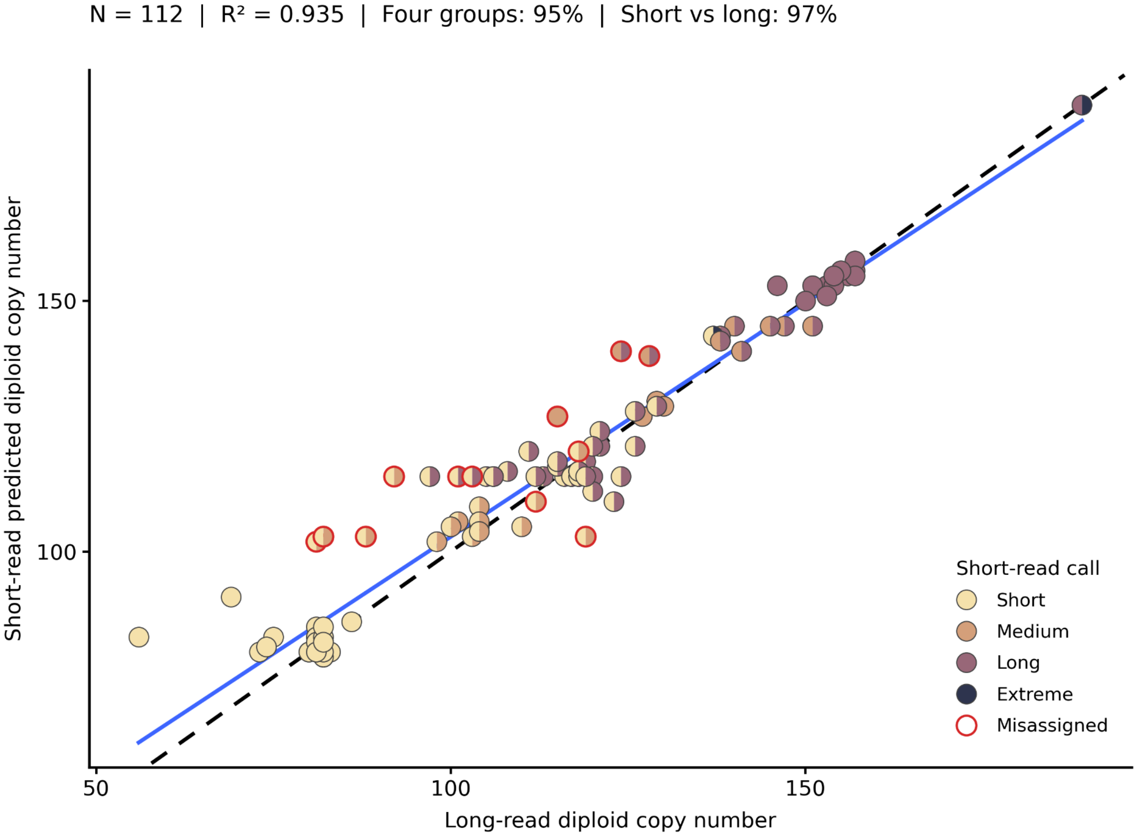


**Supplementary Fig. 4: Benchmarking short-read genotyping of the *MUC1* VNTR.** Comparison of long-read and LociTyper-estimated diploid repeat copy numbers for 112 individuals passing quality controls (**Methods**). LociTyper was run using a leave-one-out approach, excluding each tested individual’s haplotypes from the reference panel. Each point represents one individual. Colors indicate the short-read length-group calls: short (yellow), medium (orange), long (mauve), and extreme (navy). Split-color circles represent individuals assigned alleles from two different groups. Red outlines mark individuals with at least one length-group misassignment relative to the long-read genotypes. The dashed black line denotes equal copy numbers, and the blue line shows the fitted linear regression ($R^2 = 0.935$). Allele-level concordance, assessed without regard to allele order, was 95% across the four length groups and 97% when combining short/medium and long/extreme into two backgrounds.

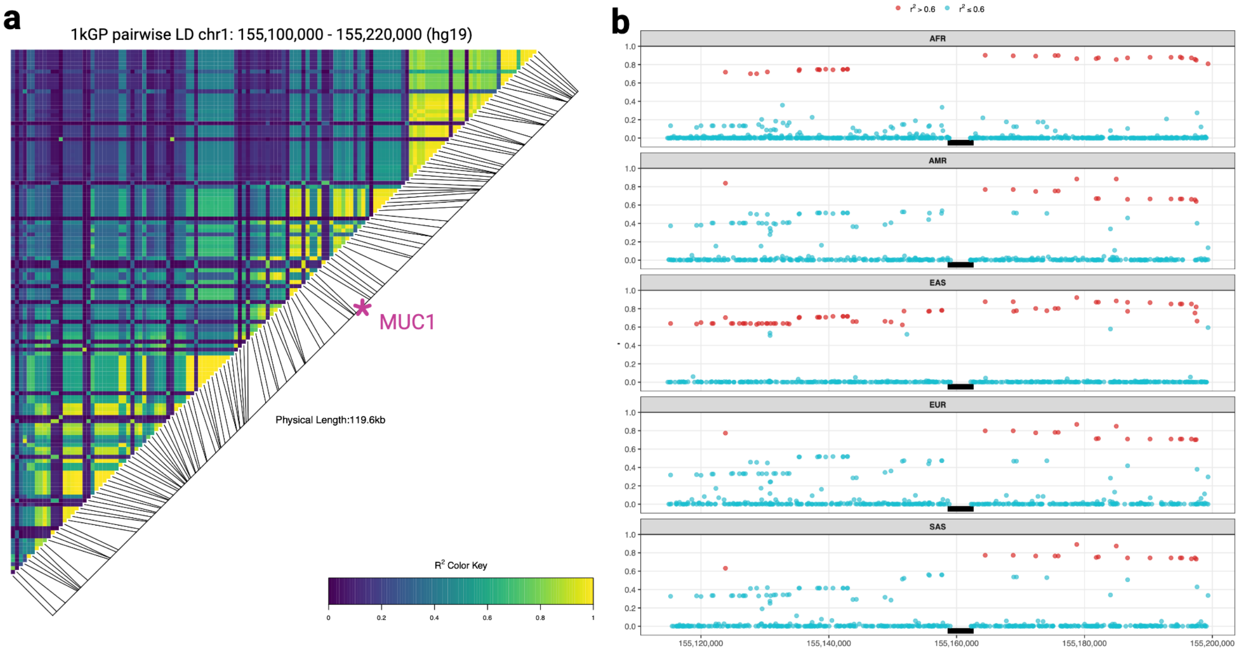


**Supplementary Fig. 5: Pairwise SNP LD and population-specific SNP tagging across the *MUC1* locus. a,** Pairwise SNP-SNP linkage disequilibrium across the broader *MUC1* region in 1000 Genomes Project individuals. The heatmap shows pairwise $r^2$ among biallelic SNPs across chr1:155,100,000-155,220,000 in hg19/GRCh37, corresponding to an approximately 120-kb window around *MUC1*. SNPs are ordered by genomic position, and the physical span of the retained variant set is approximately 119.6 kb. Color indicates pairwise $r^2$, with darker purple representing low LD and yellow representing high LD. The *MUC1* gene body is indicated by the magenta asterisk and label, positioned at approximately chr1:155.161 Mb hg19. The heatmap illustrates the broader haplotype structure across the locus, including two major LD blocks flanking the *MUC1* gene region. **b,** Population-specific LD between *MUC1* VNTR state and surrounding SNPs in 1000 Genomes superpopulations. Each point represents a SNP tested for LD with the *MUC1*-long-extreme pseudo-variant in the indicated superpopulation: AFR, AMR, EAS, EUR, and SAS. The x-axis shows hg19 genomic position across the *MUC1* region, and the y-axis shows $r^2$ between each SNP and the *MUC1*-long-extreme. Red points indicate high-LD SNPs passing the tagging threshold used in downstream tables, $r^2 \geq 0.6$, whereas cyan points indicate SNPs below this threshold. The black horizontal bar marks the *MUC1* gene interval. This panel highlights population-specific differences in the SNPs tagging *MUC1* VNTR length, including stronger or more extensive tagging in some superpopulations compared with the pooled 1000 Genomes analysis. LD patterns were also recapitulated and SNP-tags verified with the long-read haplotypes.

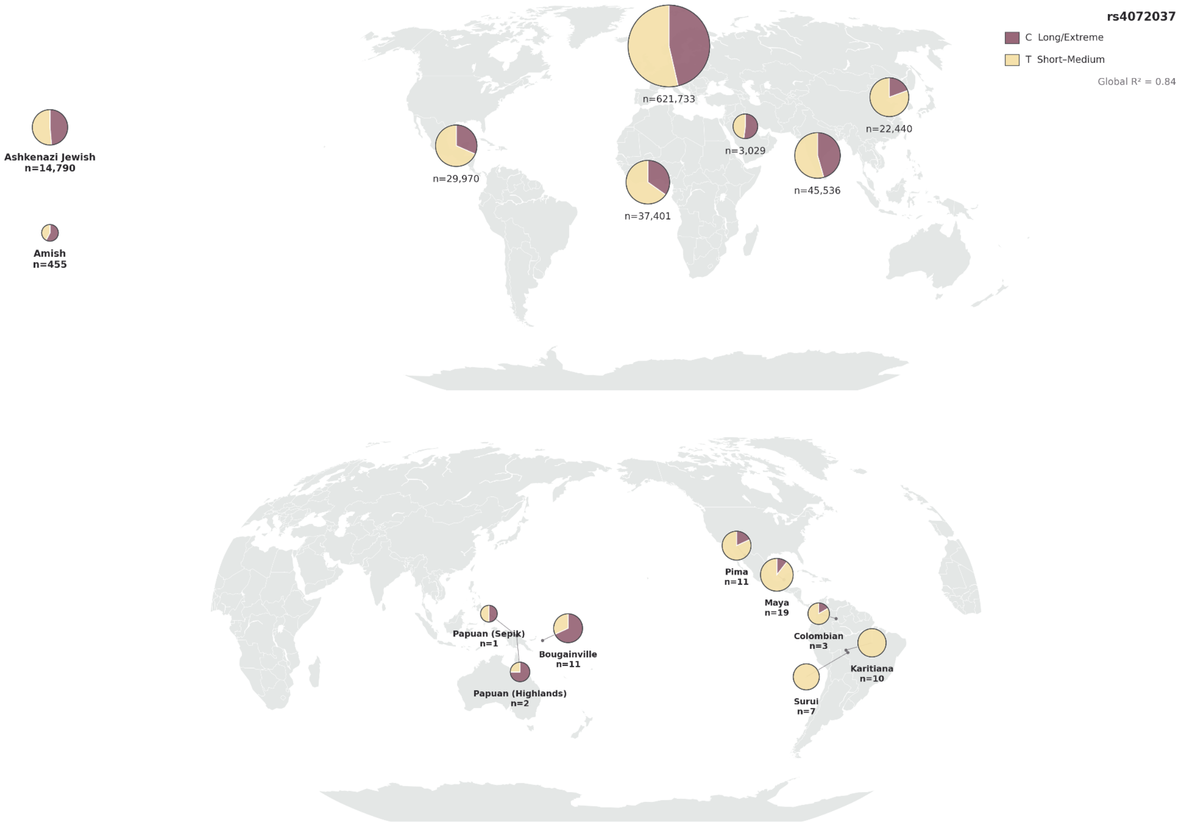



**Supplementary Fig. 6: Global distribution of the *MUC1* VNTR-tagging variant rs4072037.** Pie charts show the frequencies of the long/extreme-associated C allele (purple) and short/medium-associated T allele (yellow). The upper map presents broad genetic ancestry groups from gnomAD v4.1.1, with Ashkenazi Jewish and Amish populations shown separately at left. The lower, Pacific-centered map presents individual Native American and Oceanian populations from HGDP; leader lines indicate approximate geographic origins. Pie size reflects population sample size, with the number of individuals indicated below each pie. rs4072037 is in strong global linkage disequilibrium with long/extreme *MUC1* VNTR alleles ($r^2 = 0.84$).

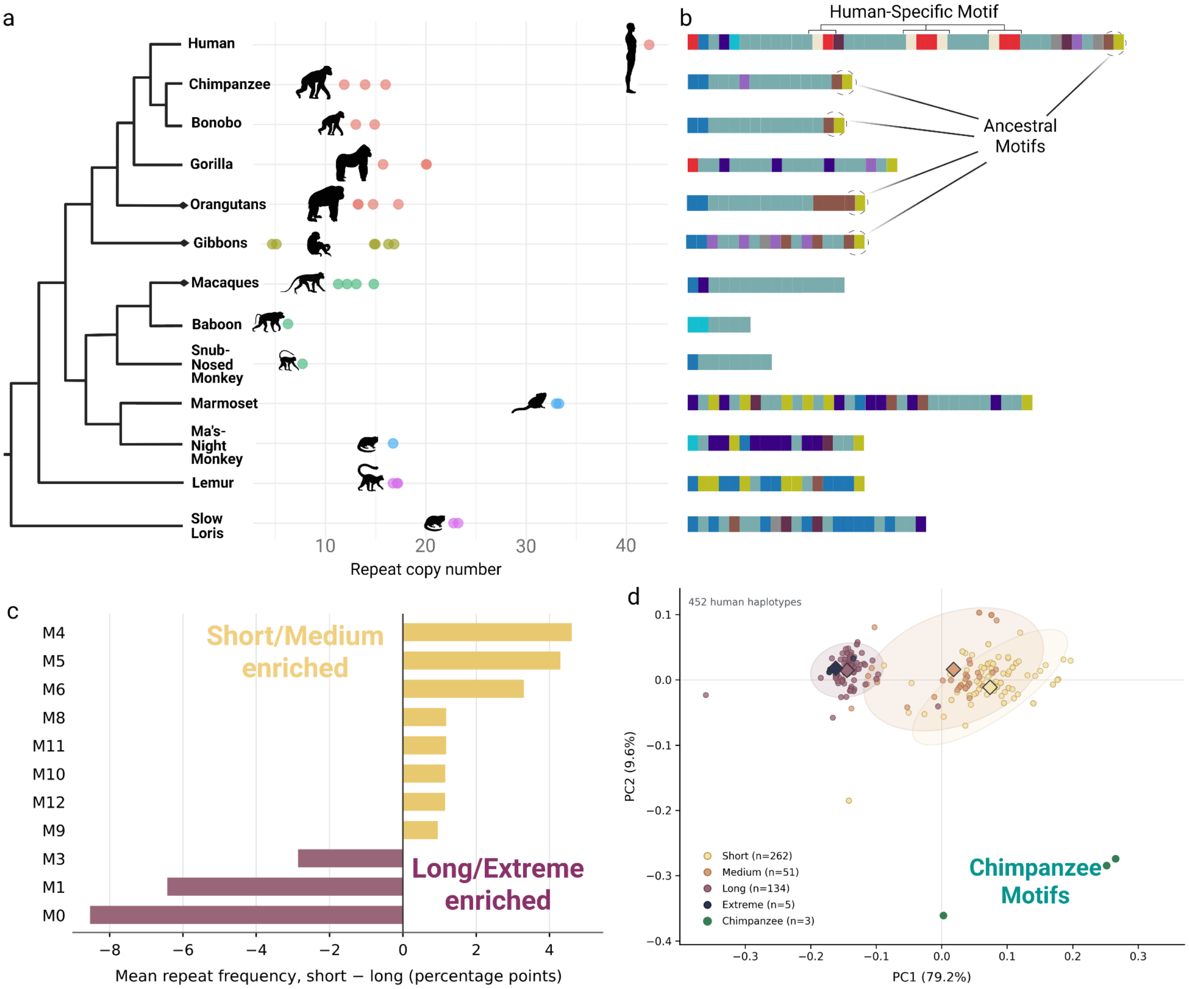


**Supplementary Fig. 7: Evolution of *MUC1* VNTR copy number and motif architecture across primates.** **a,** Repeat copy number for 33 long-read genome assemblies representing 20 primate species, arranged according to the phylogeny. Closely related species are grouped into collapsed branches, indicated by diamond-shaped tips. Colors denote major primate lineages: great apes (red), lesser apes (yellow), Old World monkeys (green), New World monkeys (blue), and strepsirrhines (purple). **b,** Nucleotide motif composition and organization of the *MUC1* VNTR across primates. Each colored square distinguishes one annotated repeat unit/type. For each displayed group, the haplotype with the greatest repeat copy number is shown. Human-specific motif patterns are highlighted as well as putatively ancestral motifs shared between humans and other primates. **c,** Repeat-motif enrichment across human length groups. Motif counts were normalized to the total repeat count of each haplotype. Bars show the difference in mean motif frequency (short minus long, in percentage points). Yellow bars indicate enrichment in short alleles ($n = 483$), with the largest increases for M4 and M5. Mauve bars indicate enrichment in long alleles ($n = 238$). M0 encodes the reference peptide and is excluded in substitution enrichment analyses. Motif names follow **Supplementary Fig. 1**. **d,** PCA of relative motif abundances in 452 human haplotypes, with three chimpanzee haplotypes (green circles) projected onto the human PCA. Human groups are short (yellow, $n = 262$), medium (orange, $n = 51$), long (mauve, $n = 134$), and extreme (navy, $n = 5$). Diamonds mark group centroids, and ellipses show 90% fitted regions for short, medium, and long haplotypes. PC1 explains 79.2% of human variation, with M6 and M4 contributing most to the short/medium end and M3 and M1 to the long/extreme end. PC2 explains 9.6%. Chimpanzee haplotypes lie closer to short/medium along PC1.

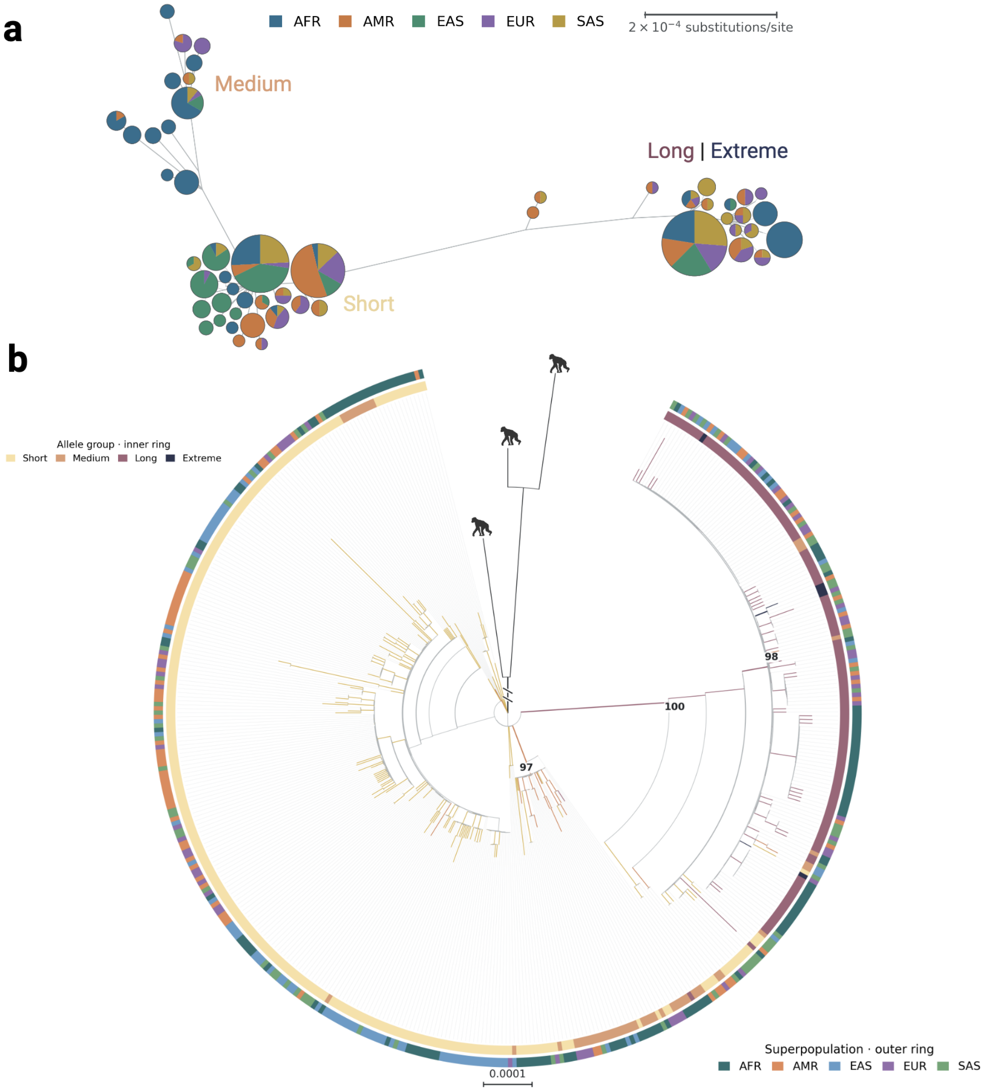


**Supplementary Fig. 8: Phylogeny of human *MUC1* VNTR haplotypes. a,** Reduced, unrooted phylogeny of *MUC1* LD-block haplotypes from the HPRC panel, summarized as 53 recurrent haplotype neighborhoods. Each circle represents one neighborhood, with circle area proportional to the number of haplotypes represented and pie slices showing its African (AFR), Admixed American (AMR), East Asian (EAS), European (EUR) and South Asian (SAS) composition. Labels indicate regions enriched for short, medium, and long or extreme alleles. Branch lengths are proportional to nucleotide divergence; the scale bar represents ($2 \times 10^{-4}$) substitutions per site. **b,** Chimpanzee-rooted maximum-likelihood phylogeny of 450 quality-controlled HPRC haplotypes and three chimpanzee haplotypes. The inner ring denotes *MUC1* allele group and the outer ring denotes superpopulation. Human branches are colored according to allele-group enrichment, whereas the three chimpanzee branches are shown in black. The long basal human-chimpanzee branch is truncated at the double-slash break to expand the shallow relationships among human haplotypes; all remaining branches are shown on the scale indicated. Numbers denote ultrafast-bootstrap support from 1,000 replicates for the principal allele-associated divergences: the basal long/extreme lineage (100%), the core long/extreme-enriched clade (98%) and the medium clade within the short-associated portion of the tree (97%). The scale bar represents 0.0001 substitutions per site. Together, the reduced and full phylogenies show a close relationship between short and medium haplotypes and a distinct, strongly supported association between long and extreme haplotypes.

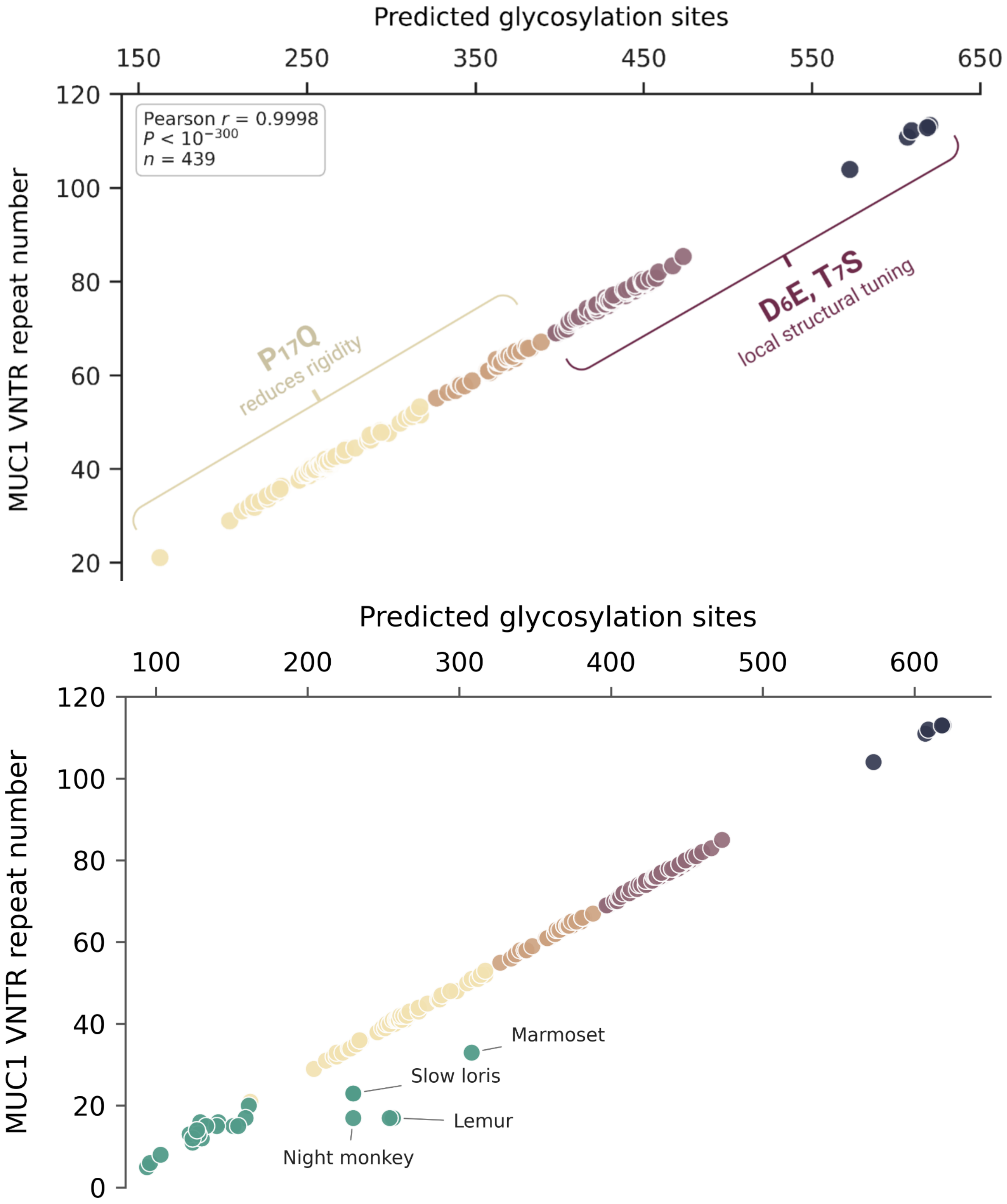



**Supplementary Fig. 9: Predicted *MUC1* O-glycosylation across humans and non-human primates.** The upper panel shows 439 human haplotypes and annotates proposed structural effects of the peptide substitutions. The lower panel adds 25 nonhuman primate assemblies. Human alleles are colored by length-group: short (pale yellow), medium (tan), long (mauve) and extreme (dark blue); non-human primates are shown in green. Most non-human primates follow the human trend, whereas the labeled New World monkeys and strepsirrhines have more predicted glycosylation sites per repeat. Points with identical coordinates may overlap.

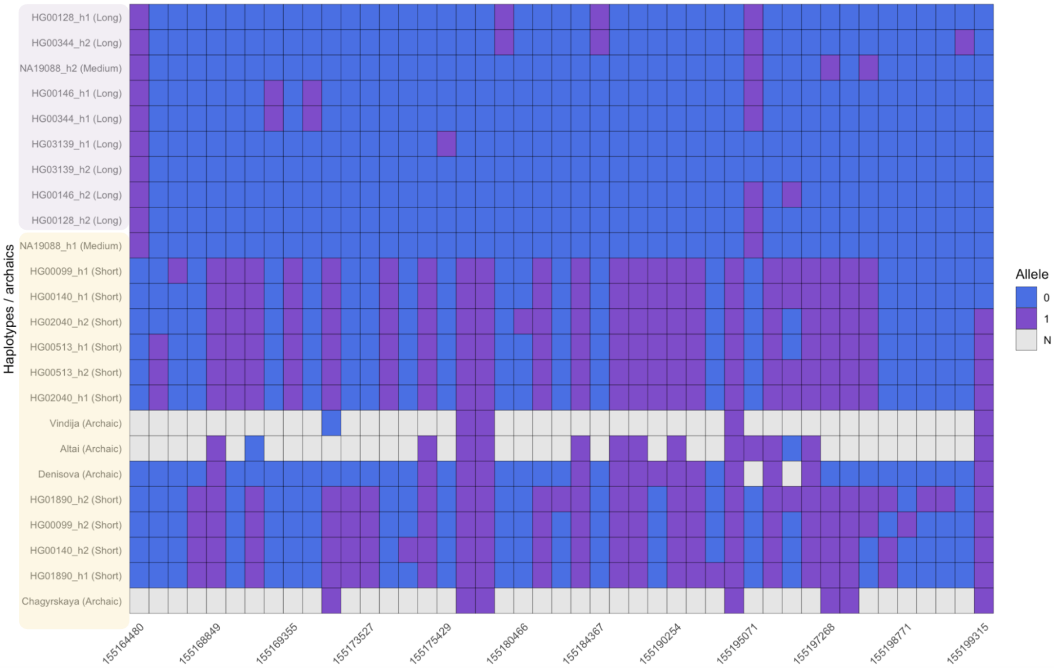


A long-associated allele
T short-associated allele

**Archaic humans (n=7)**

| Individual | Age (ka BP) | rs760077 |
|---|---|---|
| **Denisova 25** | 185.0 | **T** |
| **Denisova 11** | 98.7 | **T** |
| **Chagyrskaya** | 70.5 | **T/T** |
| **Mezmaiskaya 1** | 65.0 | **T** |
| **Vindija G1** | 50.0 | **T** |
| **Mezmaiskaya 2** | 43.4 | **T** |
| **Les Cottés** | 42.8 | **T** |

**Ancient modern humans (n=8)**

| Individual | Age (ka BP) | rs760077 |
|---|---|---|
| **ZKU002** | 45.9 | **T** |
| **Sunghir2** | 34.6 | **T** |
| **Peștera Muierii** | 33.7 | **T** |
| **NE20** | 33.6 | **T** |
| **MA1** | 24.3 | **T** |
| **Mura** | 17.0 | **T** |
| **Anzick** | 12.7 | **T** |
| **PES001** | 12.7 | **A** |

**Supplementary Fig. 10: Local haplotype structure and rs760077 genotypes in archaic and ancient modern humans. Top,** binary allele states at SNPs spanning the *MUC1* region are shown for modern human haplotypes with directly determined VNTR lengths and four high-coverage archaic genomes. Rows represent individual haplotypes or archaic genomes, columns represent SNPs ordered by genomic position, and blue, purple and grey denote alleles coded as 0,1 and missing, respectively. The archaic SNP profiles predominantly resemble those associated with short or medium VNTR alleles in modern humans, consistent with the direct VNTR genotypes. **Bottom,** rs760077 genotypes are shown for the seven archaic and eight ancient modern human specimens dated ≥12 ka BP for which the site was callable. rs760077 was selected because its A allele is associated with *MUC1*-long in present-day reference haplotypes ($r^2 = 0.89$); the alternative T allele is associated with short or medium alleles. Pale lavender denotes the long-associated A allele and pale yellow denotes the short/medium-associated T allele. All callable archaic specimens carried T, whereas PES001 carried the long-associated A allele. Single-allele and diploid calls are displayed as available, and specimens lacking an rs760077 genotype are omitted.

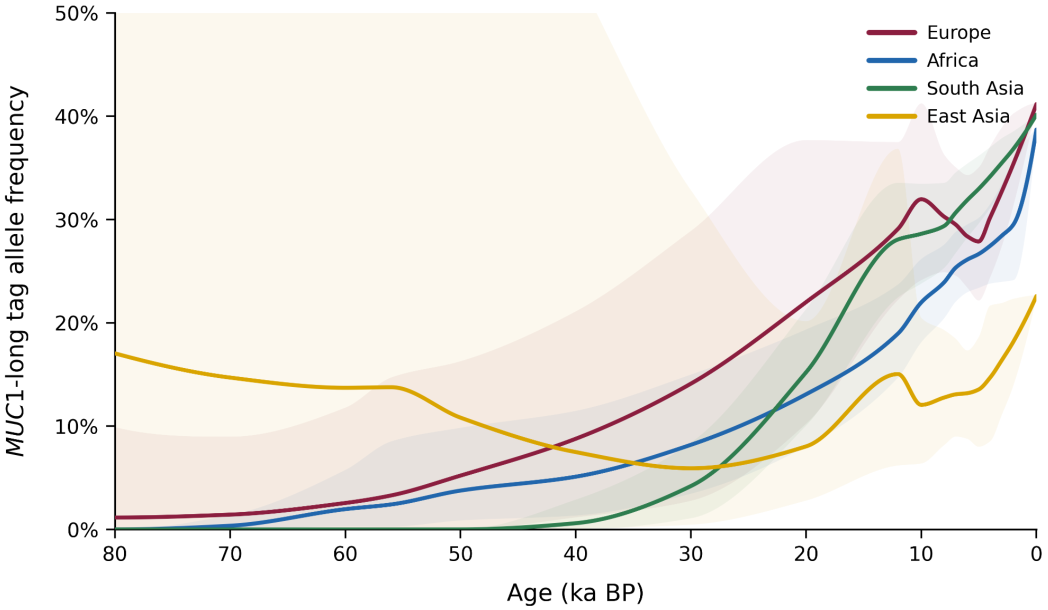


**Supplementary Fig. 11: Sensitivity of reconstructed *MUC1*-long allele-frequency trajectories to selection models.** *CLUES2* trajectories for the *MUC1*-long-associated allele rs760077-A are shown under time-varying selection models (v.s. constant selection model in **Fig. 3b**) for Africa, East Asia, Europe, and South Asia. The European reconstruction also incorporates ancient allele observations. Solid lines show posterior means and shaded ribbons show 95% credible intervals. The East Asian ribbon is clipped at the 50% plotting limit.

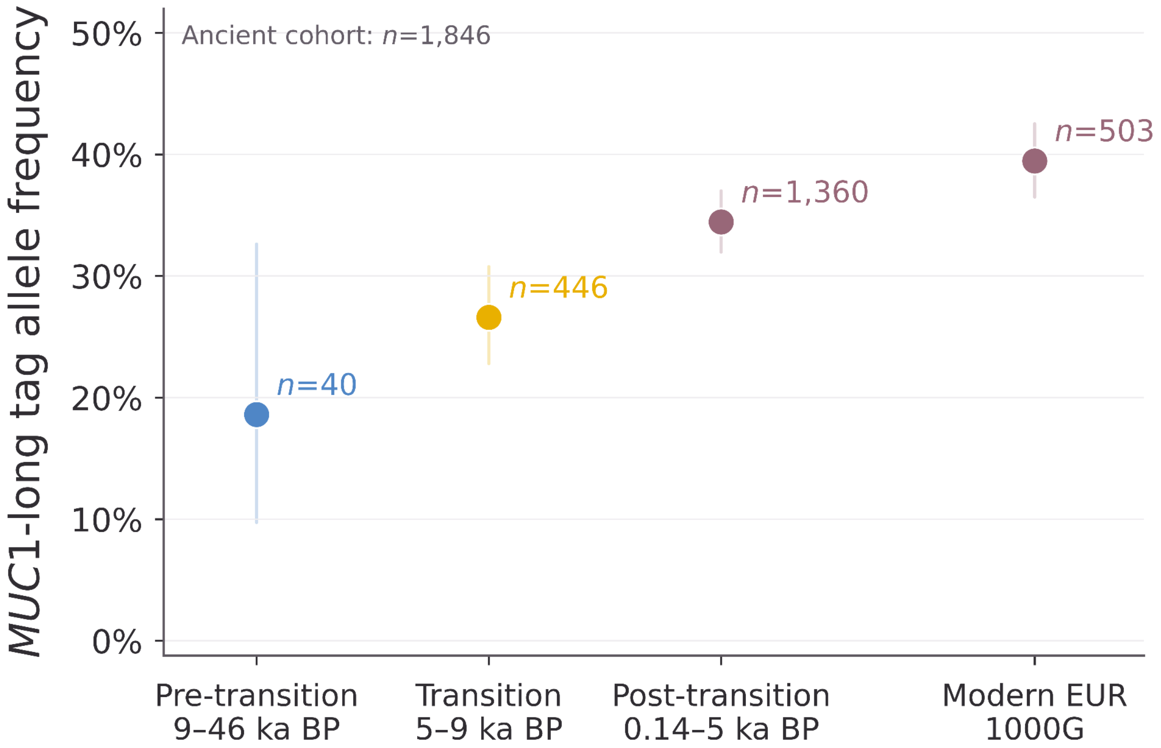



**Supplementary Fig. 12: Time-stratified frequency of the *MUC1*-long tag allele in ancient Eurasian populations.** Points show the frequency of rs760077-A, a tag for *MUC1*-long, among pre-transition (9-46 ka BP; (n=40)), agricultural-transition (5-9 ka BP; (n=446)), and post-transition (0.14-5 ka BP; (n=1,360)) individuals. The ancient dataset comprises 1,846 individuals from Europe, Anatolia, the Steppe, and additional Upper Paleolithic Eurasian individuals; archaic hominins were excluded. Present-day Europeans from the 1000 Genomes Project are shown as a modern comparator ((n=503)) and were not included in the ancient dataset. Frequencies were calculated from observed allele calls, and error bars denote 95% Wilson confidence intervals. Here, (n) denotes the number of individuals.

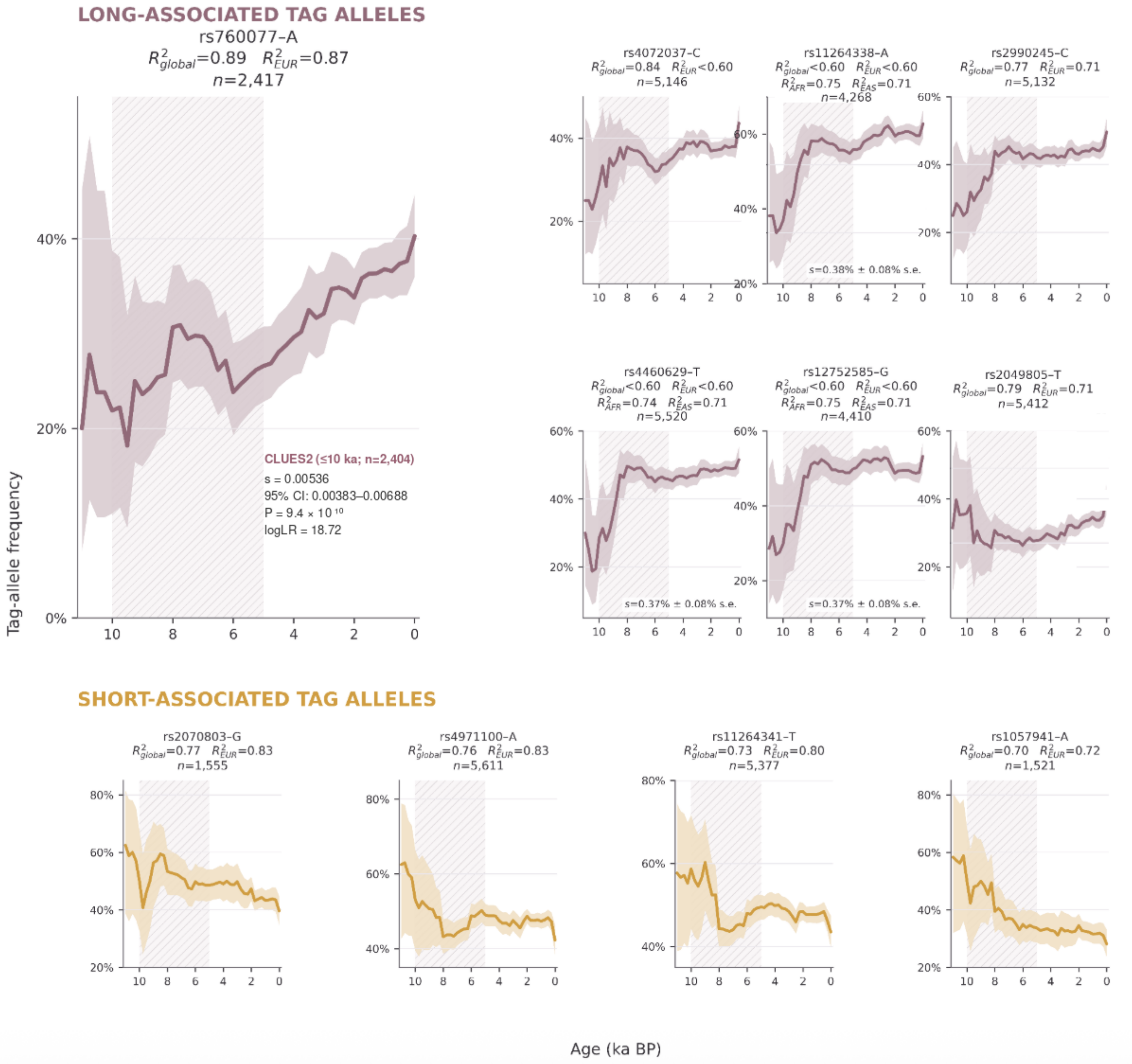


**Supplementary Fig. 13: Temporal trajectories of *MUC1* VNTR-tagging alleles in ancient populations.** Large panel: The expanded AADR cohort includes the 1,835 Pass or MERGE_PASS individuals from the main figure plus 483 Provisional Pass, 72 Questionable and 27 individuals with other assessment labels (2,417 total, of whom 2,404 were included in the CLUES2 fit for the past 10 ka, $P = 9.4$ x $10^{-10}$ ). Frequencies of six *MUC1*-long tag alleles (purple; upper rows) and four *MUC1*-short tag alleles (orange; lower row) were estimated using 2-ka moving windows. Long-tag analyses included ancient individuals from Europe, Anatolia and explicitly Steppe-associated groups, whereas Short-tag analyses were restricted to Europe and oriented according to the European short-associated allele. Solid lines represent moving-window allele-frequency estimates and shaded regions indicate Wilson 95% confidence intervals. Vertical dotted lines delimit the approximate agricultural-transition interval used here, 10-6 ka BP. Panel headings report the plotted allele, SNP-VNTR linkage disequilibrium ($r^2$) in modern global and European reference populations, and the number (n) of independently callable unique ancient individuals; African and East Asian $r^2$ values are additionally reported for population-specific Long-tag markers. Values shown as $r^2 < 0.60$ were below the reporting threshold of the LD table.

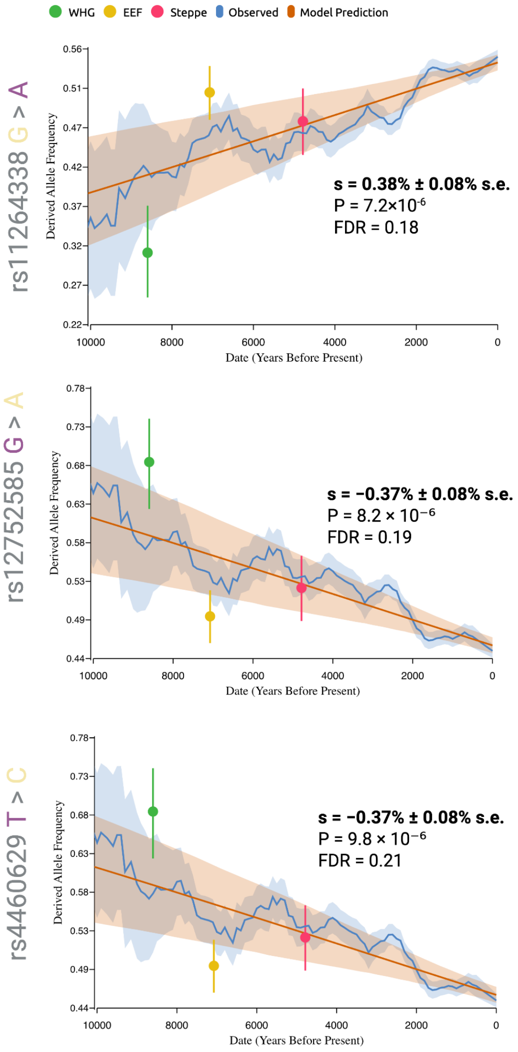



**Supplementary Fig. 14: AGES allele-frequency trajectories and selection estimates for *MUC1* VNTR-associated variants.** Trajectories and selection coefficients are shown for the derived allele at each SNP. The long-associated alleles are rs11264338-A (derived), rs12752585-G (ancestral) and rs4460629-T (ancestral). Blue lines show smoothed frequencies from imputed genotypes with 95% confidence intervals. Orange lines and shading show fitted trajectories and their uncertainty. Points and error bars show frequencies and 95% confidence intervals for western hunter-gatherers, early European farmers and Steppe pastoralists. Selection estimates used 20,374 unrelated individuals. LD with VNTR length was $r^2 < 0.52$ in Europeans. *P* values are two-sided, and FDR denotes the genome-wide false discovery rate. The three allele-frequency trajectory plots are screenshots from the AGES browser.

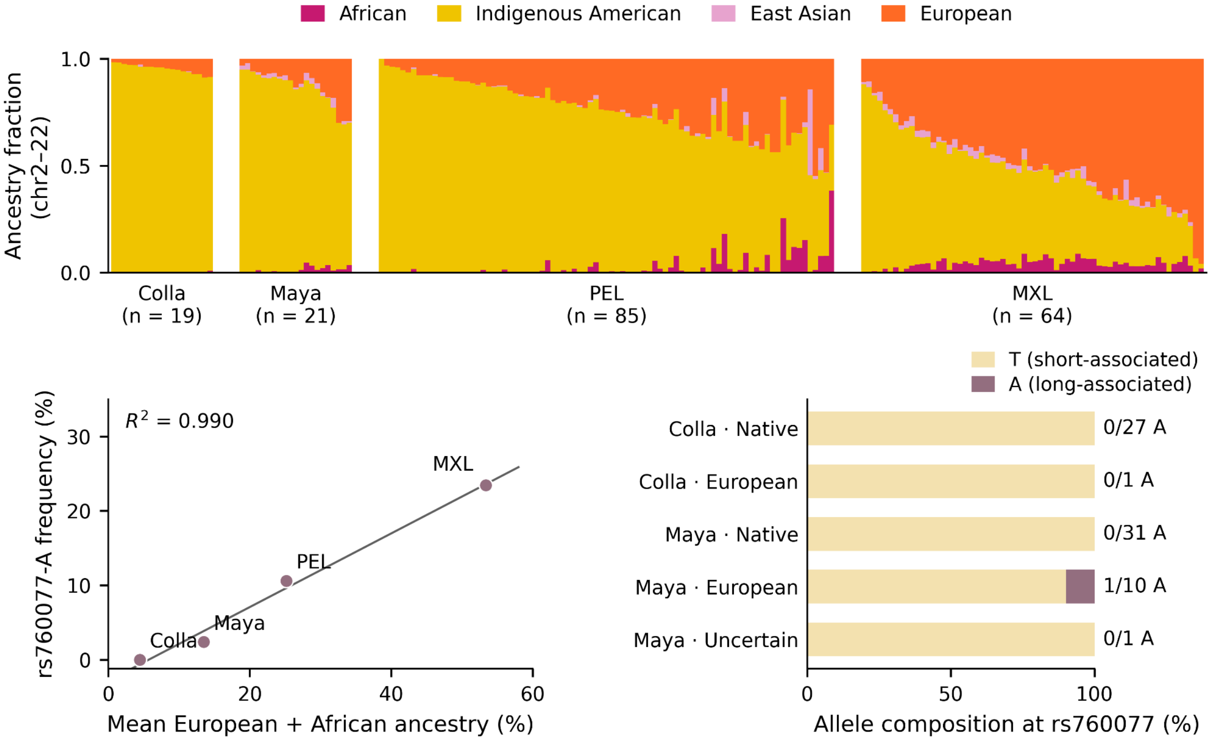



**Supplementary Fig. 15: The frequency of the *MUC1*-long-associated rs760077-A allele increases with combined European and African ancestry across four American populations. Top,** Genome-wide ancestry proportions estimated from chromosomes 2-22 in Colla highlanders ($n$ = 19), HGDP Maya ($n$ = 21), Peruvians from Lima (PEL, $n$ = 85) and individuals of Mexican ancestry from Los Angeles (MXL, $n$ = 64). Each bar represents one individual. Colors indicate African, Indigenous American, East Asian and European ancestry. Individuals are ordered by decreasing Indigenous American ancestry within each population. **Bottom-left,** Frequency of rs760077-A versus mean combined European and African ancestry. Each point represents one population, with both quantities calculated among individuals genotyped at rs760077. The line shows the unweighted linear regression across the four population means ($R^2$ = 0.990). **Bottom-right,** Frequencies of rs760077-T and rs760077-A by inferred local ancestry at *MUC1* in Colla and Maya. All 58 callable chromosomes assigned Indigenous American ancestry carried T (27 Colla and 31 Maya). The only observed A allele occurred on one of ten Maya chromosomes assigned European ancestry. Five Colla individuals lacked an rs760077 genotype. Labels give the number of A alleles over the number of callable chromosomes in each category. Source data are provided in **Supplementary Table 3**.

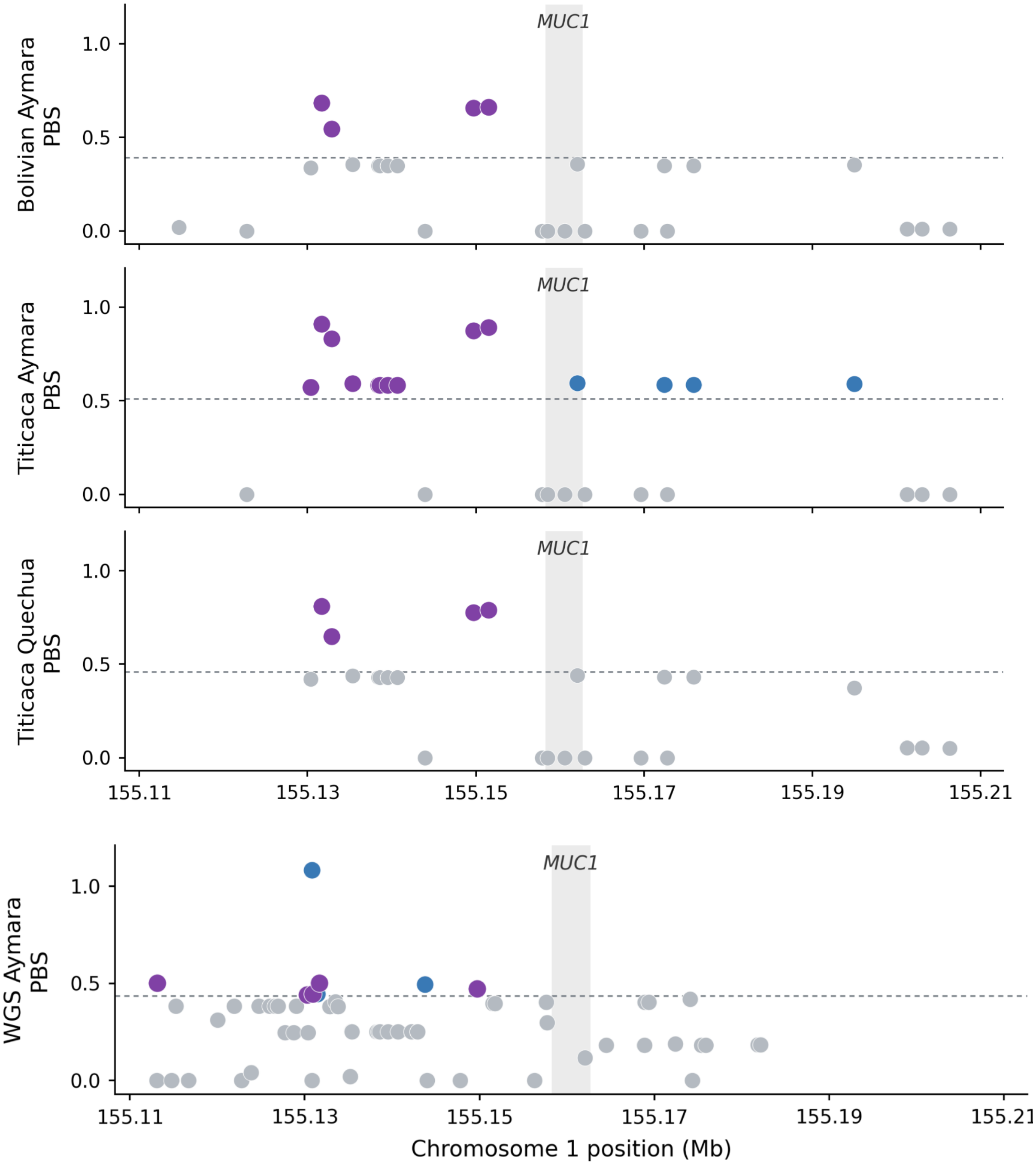


**Supplementary Fig. 16: PBS signals around *MUC1* in additional Andean cohorts.** Single-SNP Hudson PBS values around *MUC1* (±50 kb; GRCh37) from SNP arrays in Bolivian Aymara ($n = 26$), Titicaca Aymara ($n = 21$) and Titicaca Quechua ($n = 22$), and whole-genome sequencing (WGS) in Aymara ($n = 25$). Comparisons used Wichí ($n = 24$) for arrays or HGDP Maya ($n = 21$) for WGS, with YRI ($n = 108$) as outgroup. Call-rate thresholds were ≥95% and ≥80%, respectively. Dashed lines mark comparison-specific $99^{th}$ percentile thresholds across autosomes (arrays) or chromosome 1 (WGS). Purple points indicate outliers also exceeding the threshold in the Colla reference ($n = 19$), with the same highlander-enriched nucleotide; blue points indicate other outliers, and gray points fall at or below the threshold. Shading marks the *MUC1* gene body.

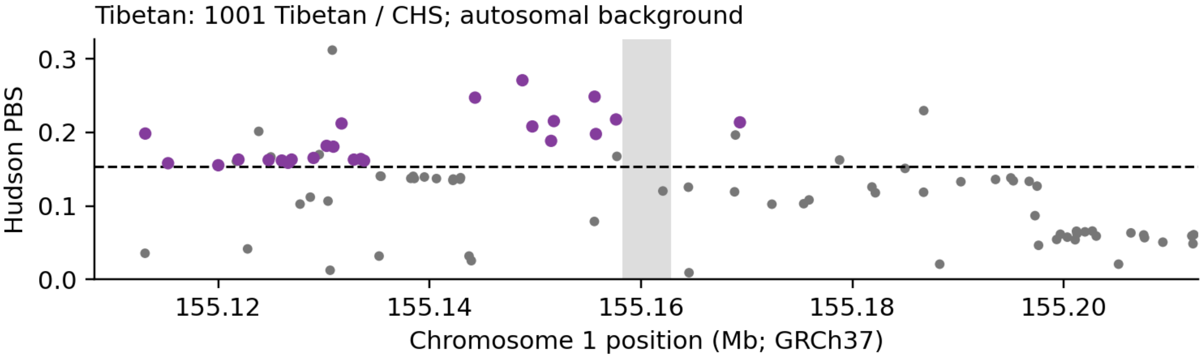


**Supplementary Fig. 17: Regional PBS signals around *MUC1* in Tibetans.** Hudson PBS was calculated for 1,001 Tibetans relative to Southern Han Chinese (CHS; $n = 105$), using Yoruba (YRI; $n = 108$) as an outgroup. The previously filtered Tibetan source callset was retained, with no additional downstream minor-allele-frequency cutoff; ≥95% called genotypes were required within each population. The dashed line marks the empirical autosomal $99^{th}$ percentile threshold. Purple points indicate SNPs also exceeding the Colla-Maya PBS $99^{th}$ percentile threshold, with the same nucleotide enriched in both highlander populations. Shading denotes *MUC1*. Coordinates are GRCh37.

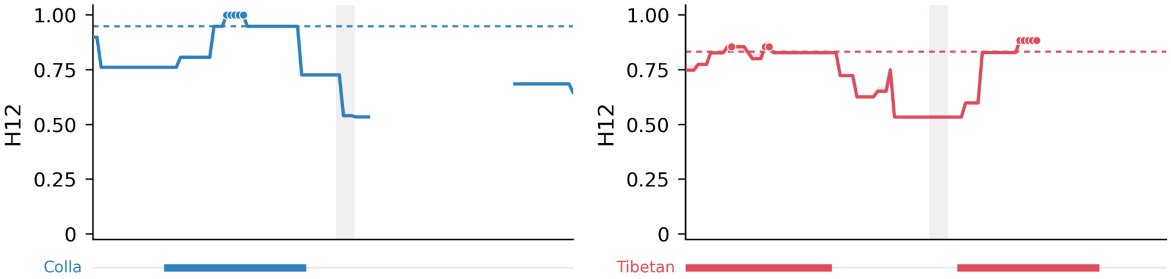


**Supplementary Fig. 18: Regional H12 profiles at the *MUC1* locus.** H12 measures haplotype homozygosity after pooling the two most frequent haplotypes. Higher values indicate that a few haplotypes account for most chromosomes in a window. H12 was calculated in 30-kb windows using SNPs with pooled minor allele frequency >5% in Colla and Tibetans. Dashed lines mark the $99^{th}$ percentile across all 22 autosomes for Colla and across chromosome 1 for Tibetans. Gray shading marks *MUC1*, and colored bars show the spans of windows exceeding the threshold.

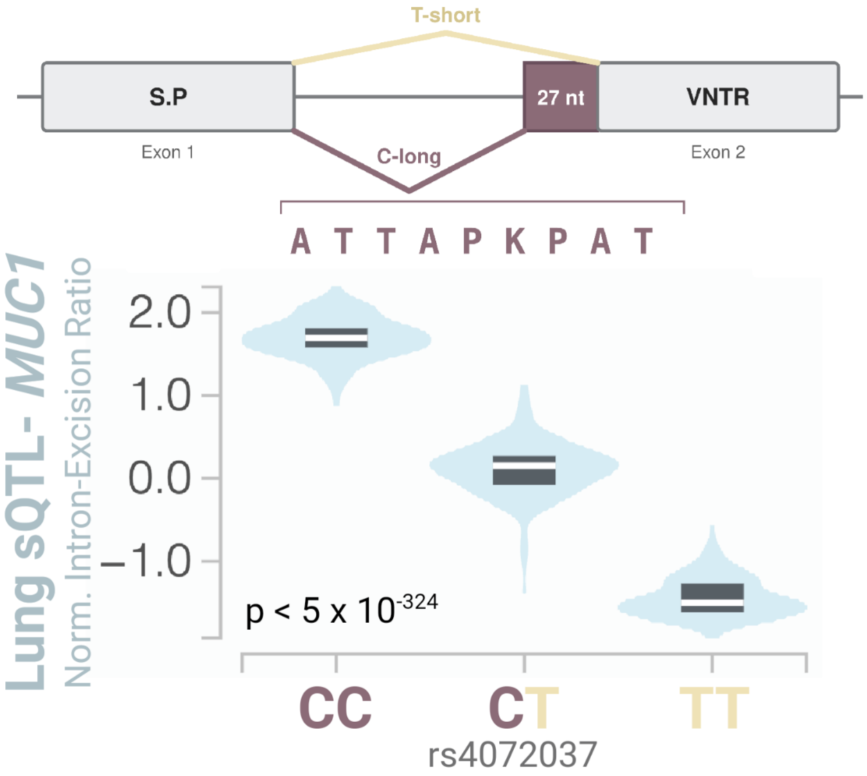


**Supplementary Fig. 19: Alternative *MUC1* splicing associated with the VNTR-long background.** The rs4072037 C allele, associated with *MUC1*-long, favors an alternative splice acceptor that includes 27 additional nucleotides at the beginning of exon 2, encoding nine amino acids (ATTAPKPAT) upstream of the VNTR. The short-associated T allele excludes this sequence. Violin plots show normalized intron-excision ratios in GTEx lung tissue stratified by rs4072037 genotype; boxes indicate the median and interquartile range. Plum and pale yellow denote long- and short-associated alleles, respectively. S.P., signal peptide; VNTR, variable number tandem repeat.

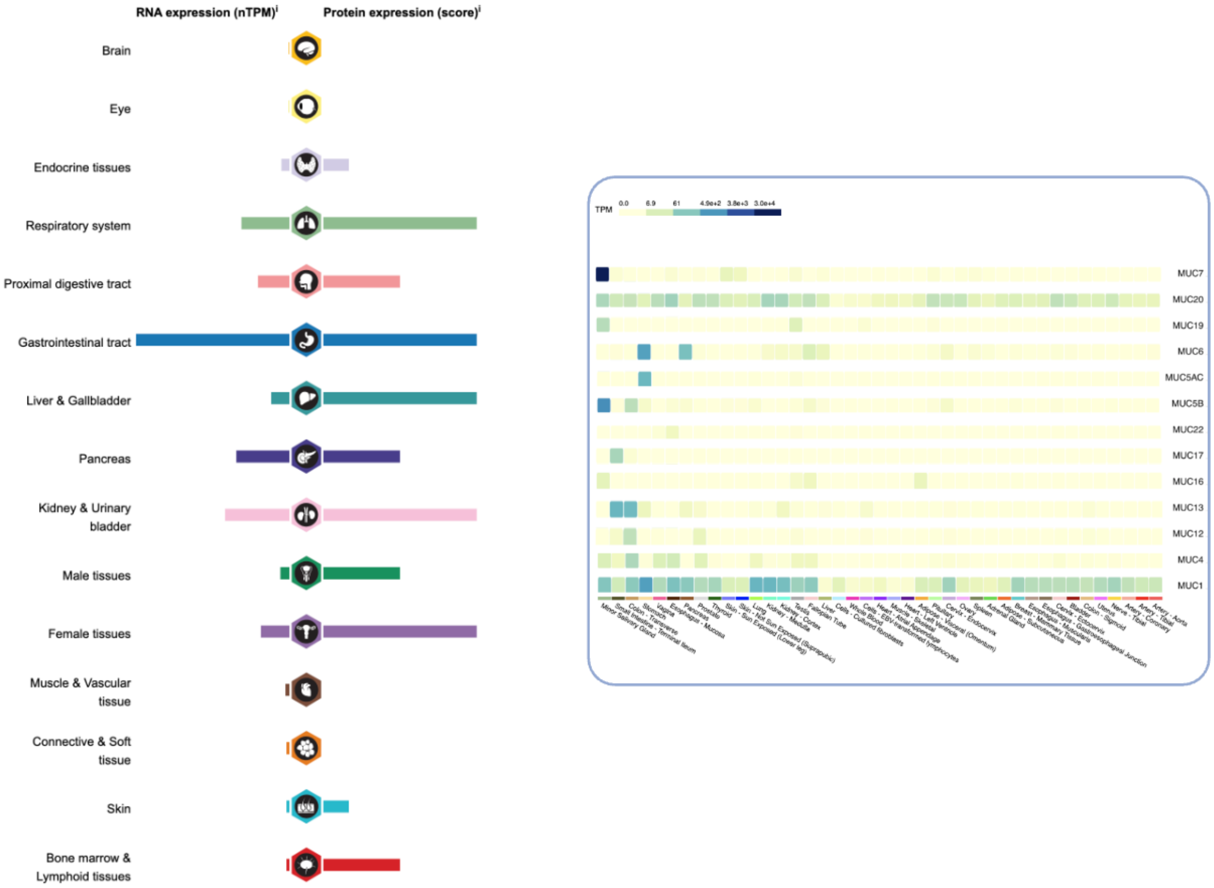


**Supplementary Fig. 20: Right,** *MUC1* human tissue expression compared to other mucins. Heatmap of relative expression across tissues (rows: mucin genes, including *MUC1*; columns: 41 GTEx tissues). Darker blue indicates higher median expression in TPM. **Left,** Human Protein Atlas consensus *MUC1* RNA expression (nTPM) and the highest immunohistochemistry-based protein expression score in each of 15 tissue groups.

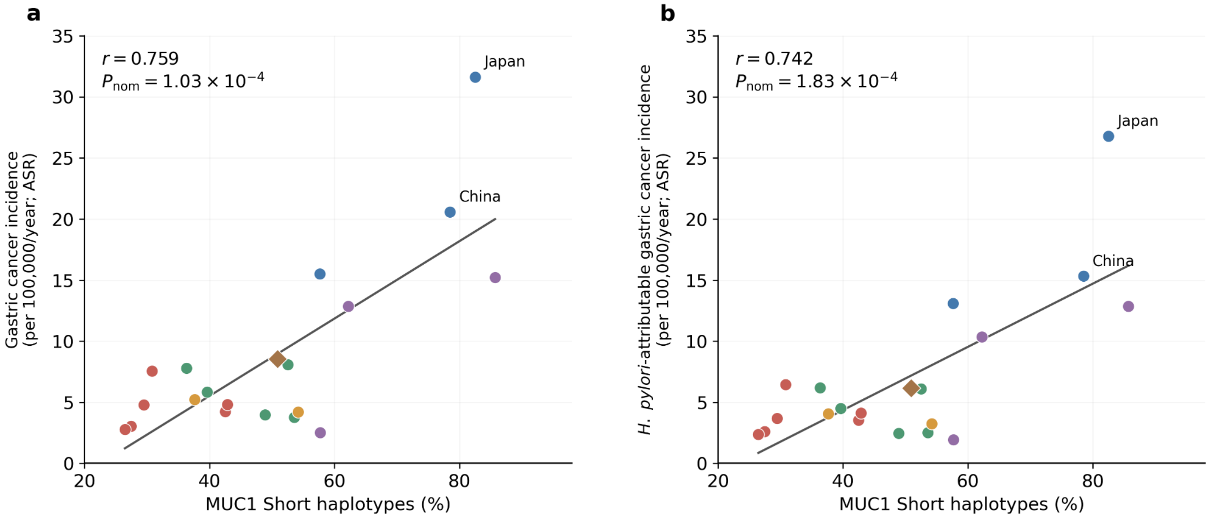


**Supplementary Fig. 21: *MUC1* short-haplotype frequency and gastric cancer incidence. a,** Total gastric cancer incidence in males and females. **b,** *H. pylori*-attributable gastric cancer incidence in males and females. Frequencies were calculated from 2,120 LociTyper-genotyped individuals across 22 populations (4,240 haplotypes), plus 112 Arab/MDE long-read haplotypes, pooled into 20 plotted groups. Circles denote superpopulations: AFR, red; AMR, purple; EAS, blue; EUR, green; SAS, ochre. The brown diamond denotes Arab/MDE. GIH, ITU, STU and MXL were excluded; CEU, ASW and MDE were assigned Europe, Africa and Western Asia rates, respectively. Rates are 2020 world age-standardized incidence per 100,000 person-years from GLOBOCAN and IARC infection-attributable estimates. Regional *H. pylori*-attributable rates were approximated using regional gastric cancer incidence multiplied by the corresponding attributable case fraction. Lines show unweighted linear fits; Pearson’s $r$ and two-sided nominal $P$ values are shown. $P$ values are exploratory and unadjusted for overlapping regional/country outcomes.

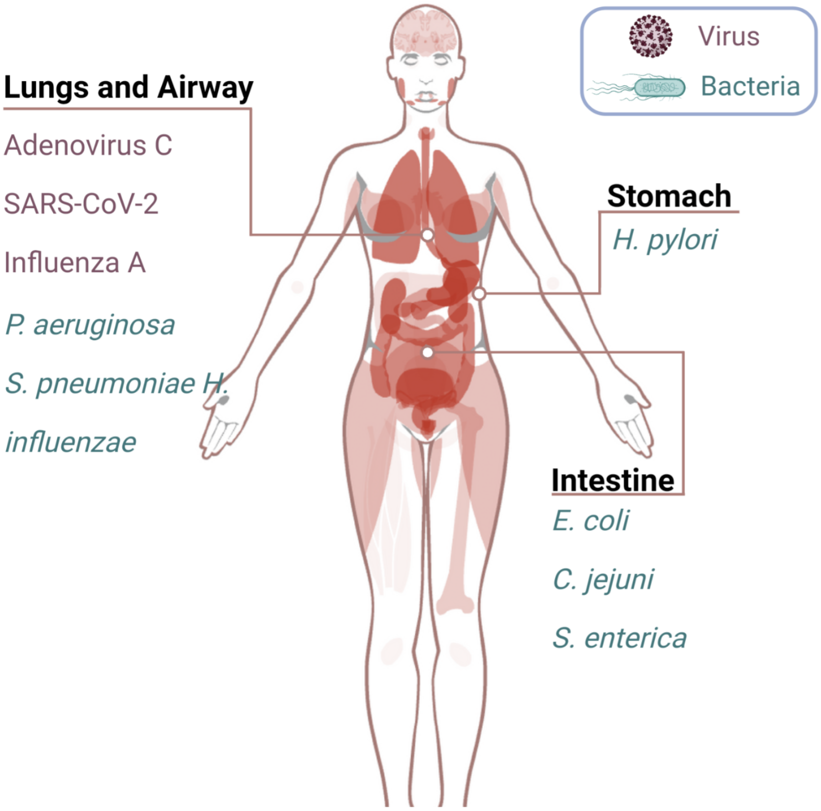


**Supplementary Fig. 22: MUC1 protein expression and representative pathogen interactions across human tissues.** Organ shading represents tissue-level MUC1 protein expression from the Human Protein Atlas, with darker red indicating higher expression. Labels identify representative pathogens reported to interact with MUC1 at respiratory and gastrointestinal epithelial surfaces, grouped by the lungs and airways, stomach, and intestine. Plum labels indicate viruses; teal labels indicate bacteria.

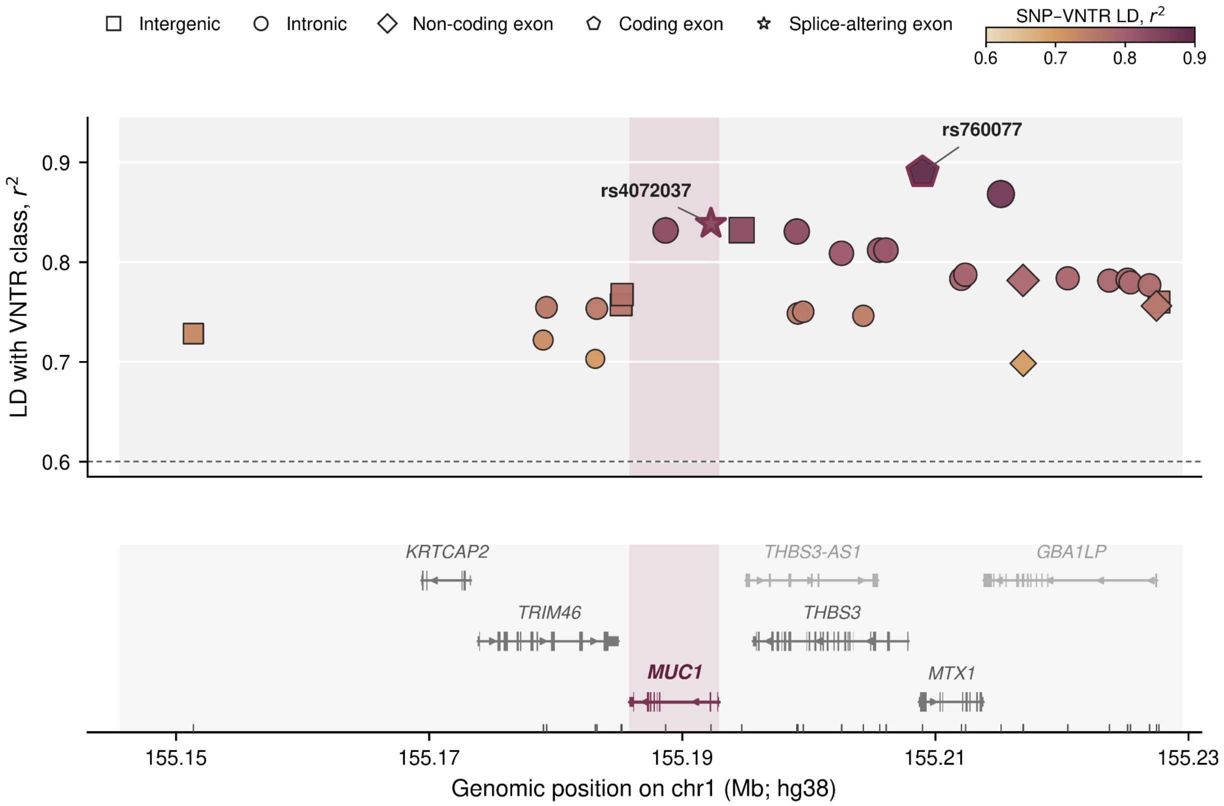


**Supplementary Fig. 23: Regional linkage disequilibrium and mutational consequences of MUC1 linked SNPs.** Linkage disequilibrium ($r^2$) between nearby SNPs and the short or combined long/extreme VNTR classes in the pooled sample. Points show SNP-VNTR associations with $r^2 \geq 0.60$, with color and size indicating LD strength and shape denoting genomic annotation. SNP mutational consequences are shown as different shapes. Shading marks the *MUC1* gene, and the lower panel shows RefSeq gene models and transcriptional orientation. Positions are shown in hg38 coordinates.

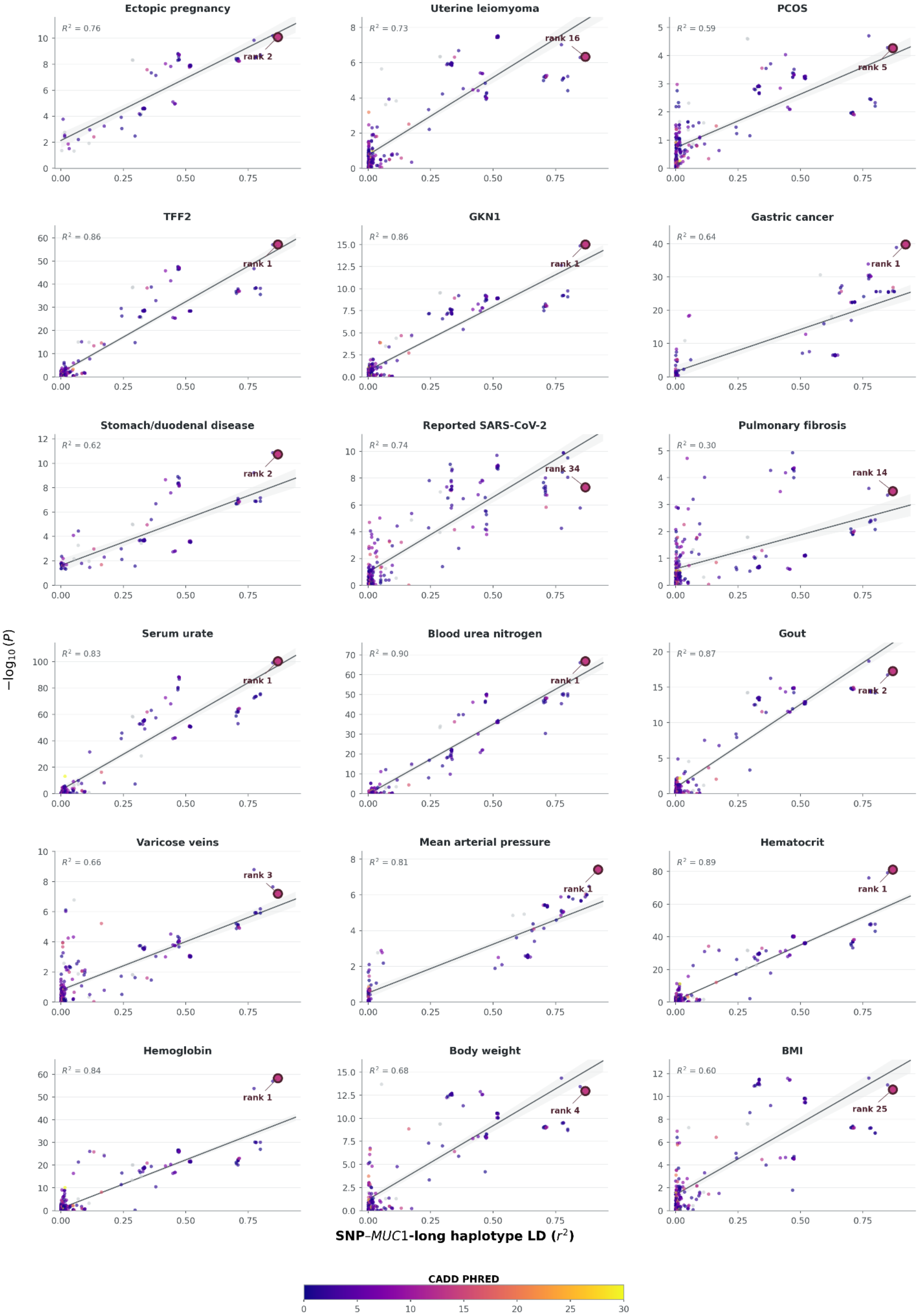

$-\log_{10}(P)$
Ectopic pregnancy
$R^2 = 0.76$
rank 2
0 2 4 6 8 10
0.00 0.25 0.50 0.75
Uterine leiomyoma
$R^2 = 0.73$
rank 16
0 2 4 6 8
0.00 0.25 0.50 0.75
PCOS
$R^2 = 0.59$
rank 5
0 1 2 3 4 5
0.00 0.25 0.50 0.75
TFF2
$R^2 = 0.86$
rank 1
0 10 20 30 40 50 60
0.00 0.25 0.50 0.75
GKN1
$R^2 = 0.86$
rank 1
0.0 2.5 5.0 7.5 10.0 12.5 15.0
0.00 0.25 0.50 0.75
Gastric cancer
$R^2 = 0.64$
rank 1
0 10 20 30 40
0.00 0.25 0.50 0.75
Stomach/duodenal disease
$R^2 = 0.62$
rank 2
0 2 4 6 8 10 12
0.00 0.25 0.50 0.75
Reported SARS-CoV-2
$R^2 = 0.74$
rank 34
0 2 4 6 8 10
0.00 0.25 0.50 0.75
Pulmonary fibrosis
$R^2 = 0.30$
rank 14
0 1 2 3 4 5
0.00 0.25 0.50 0.75
Serum urate
$R^2 = 0.83$
rank 1
0 20 40 60 80 100
0.00 0.25 0.50 0.75
Blood urea nitrogen
$R^2 = 0.90$
rank 1
0 10 20 30 40 50 60 70
0.00 0.25 0.50 0.75
Gout
$R^2 = 0.87$
rank 2
0 5 10 15 20
0.00 0.25 0.50 0.75
Varicose veins
$R^2 = 0.66$
rank 3
0 2 4 6 8 10
0.00 0.25 0.50 0.75
Mean arterial pressure
$R^2 = 0.81$
rank 1
0 2 4 6 8
0.00 0.25 0.50 0.75
Hematocrit
$R^2 = 0.89$
rank 1
0 20 40 60 80
0.00 0.25 0.50 0.75
Hemoglobin
$R^2 = 0.84$
rank 1
0 10 20 30 40 50 60
0.00 0.25 0.50 0.75
Body weight
$R^2 = 0.68$
rank 4
0.0 2.5 5.0 7.5 10.0 12.5 15.0
0.00 0.25 0.50 0.75
BMI
$R^2 = 0.60$
rank 25
0 2 4 6 8 10 12
0.00 0.25 0.50 0.75
SNP–*MUC1*-long haplotype LD ($r^2$)
CADD PHRED
0 5 10 15 20 25 30

**Supplementary Fig. 24: SNP-VNTR LD v.s. association strength of MUC1 SNPs.** Each panel shows allele-matched SNPs from the *MUC1* region for a trait. The x-axis represents SNP linkage disequilibrium ($r^2$) with the *MUC1*-long VNTR group and the y-axis represents association significance ($-\log_{10}(P)$). Lines show linear regressions with 95% confidence intervals; each panel reports the regression $R^2$. Points are coloured by CADD v1.7 PHRED scores. rs760077 is identified by a thick maroon outline and labelled with its association *P*-value rank among the regional SNPs. European LD was used except for the BioBank Japan gastric cancer and mean arterial pressure analyses, for which East Asian LD was used.

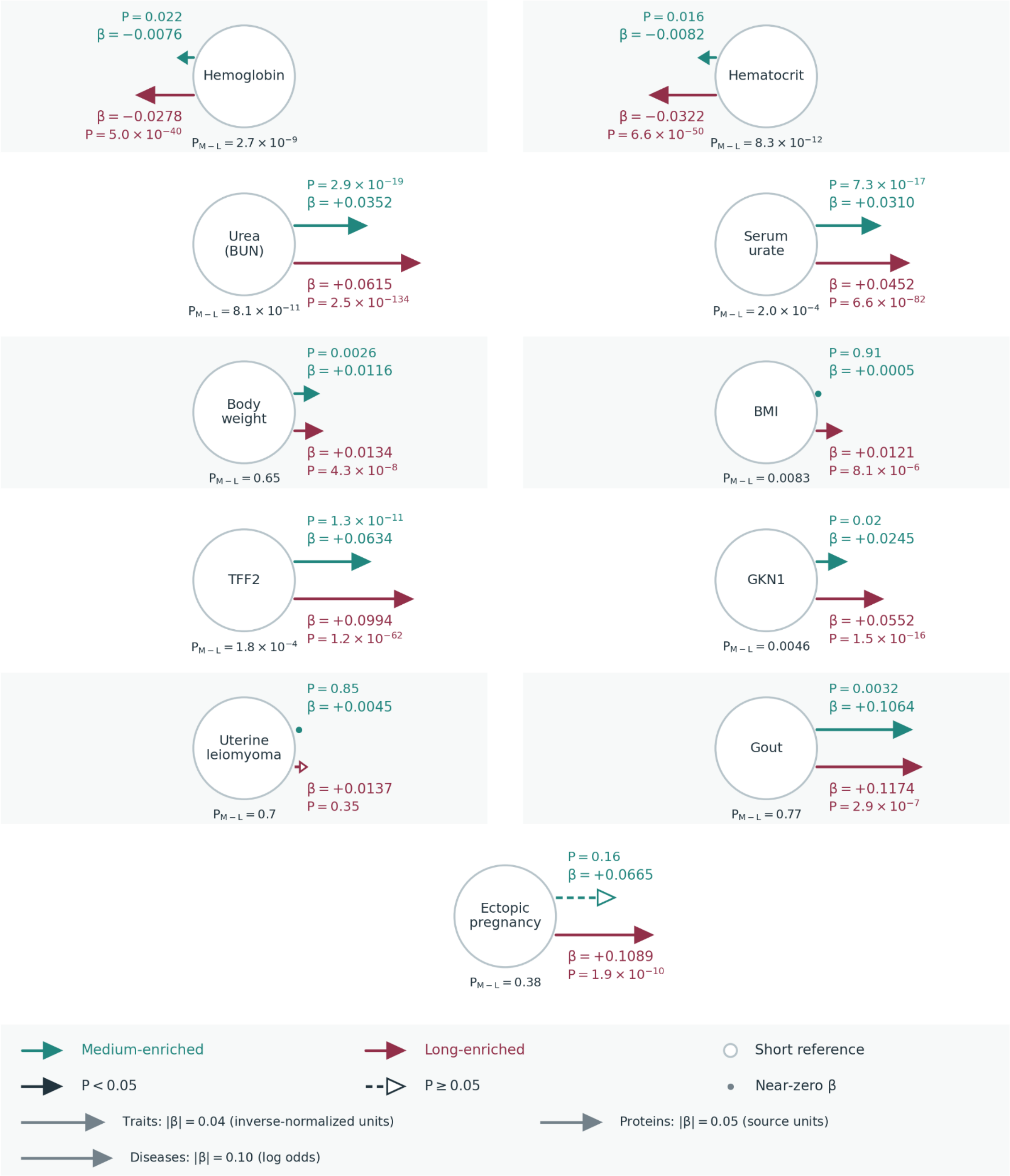


**Supplementary Fig. 25: Comparison of medium- and long- *MUC1* phenotype associations.** Upper teal arrows indicate the medium-tag allele rs141942982-T, and lower maroon arrows indicate the long-tag allele rs760077-A. Estimates were obtained by approximate joint analysis of GWAS summary statistics, accounting for the association of each SNP with the other. Circles mark the short-tag model reference. Arrows point left for lower trait values or disease odds and right for higher values or odds. Arrow extension is proportional to absolute β, with separate scales for quantitative traits, proteins and diseases, as indicated. Quantitative-trait effects are expressed in inverse-normalized units, protein effects in source phenotype units and disease effects in approximate log-odds units. Solid, filled arrows indicate $P < 0.05$; dashed, open arrows indicate $P \geq 0.05$; dots indicate near-zero estimates. Labels report signed β and nominal two-sided approximate Wald *P* values. $P_{M-L}$ compares the medium- and long-tag coefficients using their joint covariance. All *P* values are uncorrected for multiple comparisons.

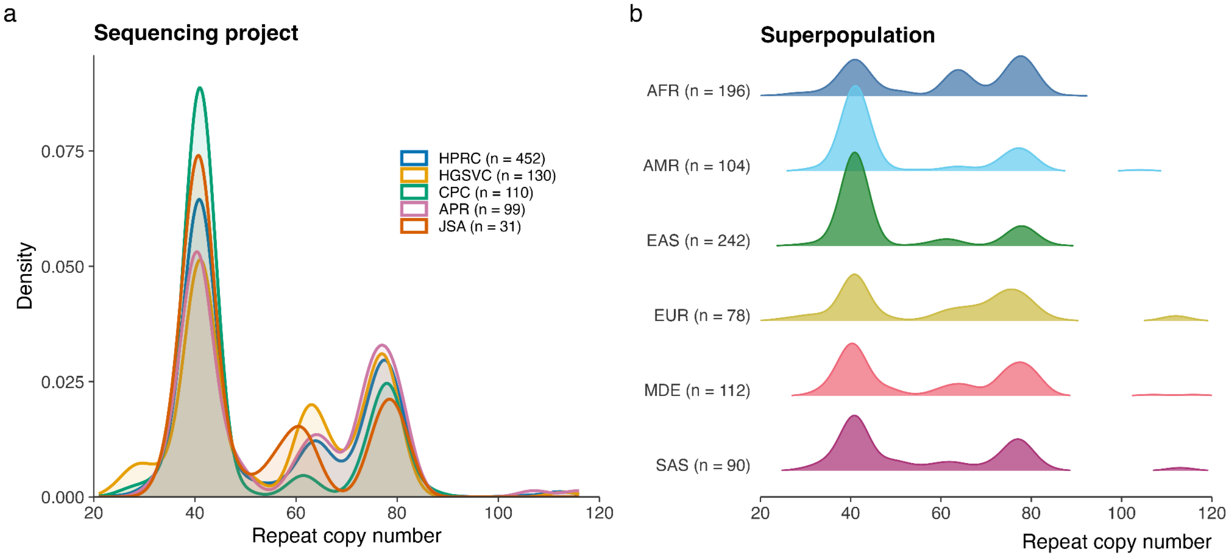


**Supplementary Fig. 26: *MUC1* VNTR copy number distributions across long-read sequencing projects and human superpopulations. a,** Kernel-density estimates of MUC1 VNTR repeat copy number for 822 successfully resolved long-read haplotypes, stratified by sequencing project. HPRC combines phase 1 and phase 2 data (n = 452 haplotypes), HGSVC combines phase 2 and phase 3 data (n = 130), and CPC (n = 110), APR (n = 99), and JSA (n = 31) represent phase 1 data. Each curve is normalized within its project and was estimated using a Gaussian kernel with a common bandwidth of three repeats. **b,** Ridgeline density distributions of the same 822 haplotypes stratified by superpopulation: African (AFR; n = 196), admixed American (AMR; n = 104), East Asian (EAS; n = 242), European (EUR; n = 78), Middle Eastern (MDE; n = 112), and South Asian (SAS; n = 90). All ridgelines were calculated using the same three-repeat bandwidth; ridge height represents kernel density rather than superpopulation sample size. The principal copy number modes are retained across superpopulations, whereas their relative prominence differs.

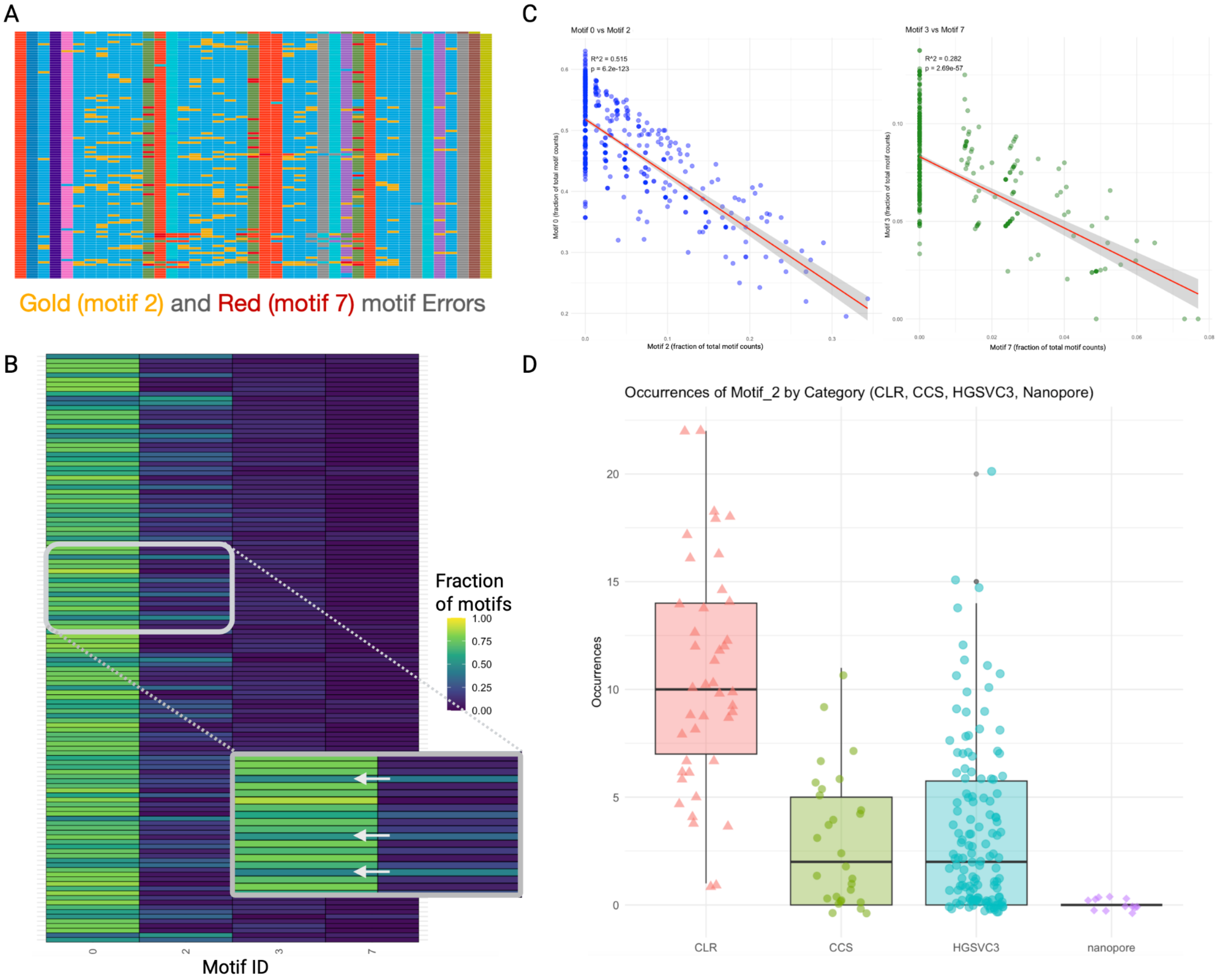


**Supplementary Fig. 27: Detection of sequencing errors from human assemblies. a,** A subsection of the waterfall plot generated by *vamos* for *MUC1* VNTR in **Fig. 1** prior to motif error correction. Each square color represents a motif as defined in **Supplementary Fig. 1**. The gold and red squares indicate the error motifs M2 and M7. **b,** Heatmap of haplotype-wise composition for motifs 0, 2, 3, and 7. For each haplotype, counts were normalized within these four motifs so fractions sum to 1. Haplotypes with zero counts at M2 or M7 were excluded. Columns are ordered as motif 0 → 2 → 3 → 7; color encodes fraction (0-1; viridis scale). A zoomed view of the heatmap is shown to visualize correlation between M0 and M2. **c,** The left panel shows the relationship between motif 0 and motif 2 across all haplotypes. Each axis shows the fraction of total motif counts for the indicated motif (motif count divided by the haplotype’s total across all motifs). The red line is the ordinary least-squares fit with a shaded 95% CI. The plot annotates $R^2$ =0.515 and the $P$ = 6.2e-123 for the slope. The right panel shows the same analysis as the left panel for M3 versus M7 (fractions of total across all motifs); $R^2$ = 0.282 and $P$ = 2.69e-57 are annotated. **d,** Box plots show occurrence of M2 error within *MUC1* VNTR in human assemblies sequenced with different technologies: continuous long read (CLR; red triangles), circular consensus sequencing (CCS; green circles), high-fidelity (HiFi [HGSVC3]; blue circles), and Oxford nanopore (purple diamonds).
